# Allostatic load, longitudinal kidney decline and ferroptosis susceptibility in diabetes: two-cohort evidence integrated with kidney multi-omics

**DOI:** 10.64898/2026.12.10.26370115

**Authors:** Dong Cui, Jingbin Zhang, Yuan Kong, Xiang-Yu Ma, Hao Yu

**Author notes:** Dong Cui and Jingbin Zhang are co-first authors and contributed equally to this work. Co-corresponding authors: Xiang-Yu Ma and Hao Yu. **Declarations of interest:** none.

## Abstract

**Aims:** Whether cumulative physiological stress (“allostatic load”, AL) accelerates kidney function loss and is linked to ferroptosis susceptibility in diabetic kidney disease (DKD) is unknown.

**Materials and methods:** We analysed **2,011** US adults with diabetes (NHANES 1999–2010, 20-year mortality linkage) and **1,620** Chinese adults with diabetes (CHARLS 2011–2023, repeat creatinine in 2015), using a modified 7-component AL score excluding glycaemic and renal markers. Survey-weighted Cox and logistic models estimated mortality and longitudinal eGFR decline; biomarker mediation, glomerular transcriptomes with a machine-learning signature, single-nucleus RNA-seq, Mendelian randomisation (MR) and drug repositioning were integrated.

**Results:** In NHANES, AL ≥ 3/7 predicted all-cause mortality (HR **2.41**, 95% CI 1.81–3.20); an iron/oxidative composite mediated 16.7%. In CHARLS, the mortality association was not replicated (HR 0.91, 0.67–1.24), but AL ≥ 3 independently predicted 4-year eGFR decline ≥ 30% (OR **3.01**, 1.37–6.59), incident eGFR < 60 mL/min/1.73 m² (OR 2.34) and a 0.83 mL/min/1.73 m²/year steeper slope; uric acid partially mediated the decline. DKD glomeruli showed GPX4/FTH1/FTL depletion with SLC7A11 induction; a 6-gene stress × ferroptosis signature discriminated DKD across cohorts and localised to podocytes; MR analyses were null.

**Conclusions:** Cumulative physiological stress predicts longitudinal kidney function loss across two national diabetic populations and tracks a ferroptosis-susceptibility state in the diabetic kidney; the mortality association was context-dependent. As six of seven AL components are routinely measured and modifiable in primary care, AL offers a tractable entry point for kidney-risk stratification.

## Introduction

Diabetic kidney disease (DKD) remains the leading cause of end-stage renal disease worldwide, and its prognosis is driven less by glycaemia alone than by the cumulative burden of physiological derangements accompanying chronic metabolic and psychosocial stress [1-3]. Allostatic load (AL) operationalises this burden as a multi-system composite of neuroendocrine, cardiovascular, metabolic and inflammatory biomarkers [4,5]. Higher AL predicts mortality and cardiovascular events in general and diabetic populations [6,7] and chronic kidney disease outcomes [8], yet the molecular pathways translating stress wear-and-tear into organ damage remain unclear, and longitudinal replication across independent national cohorts is untested. Ferroptosis, an iron-dependent, lipid-peroxidation-driven form of regulated cell death governed by the GPX4–system xᶜ⁻ axis and iron sequestration machinery [9,10], has emerged as a mechanism of the complications of diabetes: experimental DKD involves ferroptotic injury of podocytes and tubular cells [11-13], and population studies link iron-homeostasis biomarkers to diabetes outcomes [14,15]. Whether chronic physiological stress fosters a ferroptosis-permissive milieu in the diabetic kidney – connecting two independently validated risk domains – has not, to our knowledge, been tested.

We hypothesised that (i) high AL independently worsens survival and accelerates kidney function decline in diabetes across independently sampled populations, and (ii) the diabetic kidney carries a measurable stress × ferroptosis transcriptional signature that is genetically and pharmacologically actionable. We tested this using an exclusively public-data design spanning two nationally representative cohorts – NHANES (USA; 20-year mortality linkage) and CHARLS (China; 12-year mortality follow-up with repeat creatinine at 4 years) – together with three kidney transcriptome cohorts (GEO), single-cell localisation (CELLxGENE) and genetic/pharmacological causal layers (cis-MR, genome-wide MR, LINCS drug repositioning, Human Protein Atlas proteomics) [16].

## Subjects, Materials and Methods

### Study design and data sources

All data were public and de-identified; no new human or animal experiments were performed. The design comprised (A) an epidemiological layer in two national cohorts (NHANES; CHARLS), (B) a transcriptomic/machine-learning layer, (C) a single-cell localisation layer and (D) genetic and pharmacological translation layers (Supplementary Figs. S5 and S11).

### Cohort: NHANES 1999–2010 with mortality linkage

Adults aged ≥ 20 years with diabetes from six NHANES cycles (1999–2010) [17] were linked to the NCHS Linked Mortality File (through 31 December 2019); diabetes comprised self-reported diagnosis, glucose-lowering medication, HbA1c ≥ 6.5% (48 mmol/mol) or fasting plasma glucose ≥ 126 mg/dL. Analyses used the fasting subsample with complete AL biomarkers and positive fasting weights (n = **2,011**). To avoid circularity with diabetes and kidney outcomes, the modified 7-component AL score excluded HbA1c and creatinine: systolic and diastolic blood pressure, total cholesterol, triglycerides, body mass index and C-reactive protein scored 1 above the sex-specific 75th percentile, plus serum albumin below the 25th (range 0–7; thresholds are sample-internal quantiles, i.e. relative rather than clinical cut-offs) [18,19]. Outcomes were all-cause and cardiovascular mortality (UCOD_LEADING 001 and 005).

Survey-weighted Cox models (R survey, svycoxph) incorporated fasting weights, strata and primary sampling units: M1 crude; M2 + age, sex; M3 + education, poverty–income ratio, smoking, alcohol, HbA1c and eGFR (race-free CKD-EPI 2021 [20]; complete cases n = 1,465). Sensitivity analyses comprised a conventional 9-component score, 2-year landmark, Fine–Gray competing risks, PHQ-9 and metabolic-syndrome (MetS) adjustment (ATP III; glucose criterion universally met, so ≥ 2 of the 4 remaining criteria required). Biomarker mediation (GGT, uric acid, LDH, serum iron, ferritin) used survey-weighted product-of-coefficients with 1,000 bootstrap replicates and a pre-specified ferroptosis-prone composite z-score (low serum iron, high log-GGT, high uric acid, high log-LDH) as joint mediator.

### Replication cohort: CHARLS 2011–2023 with longitudinal eGFR

CHARLS is a nationally representative cohort of Chinese adults aged ≥ 45 years [21]. Baseline (2011) participants with diabetes (self-reported diagnosis, glucose-lowering medication, HbA1c ≥ 6.5% or fasting glucose ≥ 126 mg/dL) and complete AL biomarkers formed the replication sample (n = **1,620** of 2,318 candidates). The AL score was constructed identically, except that HDL cholesterol (scored 1 below the sex-specific 25th percentile) substituted for the unavailable serum albumin of the original Seeman battery [22]; pre-specified alternative scorings (6-component; uric-acid-substituted; waist-extended) informed sensitivity analyses. All-cause mortality through 2023 was assembled from five sources across waves 2–6 (exit interviews, respondent-status codes and sample information); death times were interval-censored and analysed at interval midpoints, with bounds in sensitivity analyses. eGFR (race-free CKD-EPI 2021 [20]) was computed at baseline and 2015; the primary kidney endpoint was eGFR decline ≥ 30%, a widely used surrogate endpoint [23], with ≥ 40% decline, incident eGFR < 60 mL/min/1.73 m² and the annualised slope as secondary endpoints, all adjusted for baseline eGFR. Cox and logistic/linear models incorporated blood-sample weights with community-clustered robust variance and a pre-specified covariate ladder (Model 1: age and sex; Model 2: plus education, rural residence, smoking and alcohol; Model 3: plus HbA1c and baseline eGFR); unweighted models and MetS adjustment were sensitivity analyses.

### Kidney transcriptomics and the stress × ferroptosis gene set

GSE96804 (glomeruli from 41 DKD vs 20 control donors) was the discovery cohort and GSE30122 (glomeruli 9 DKD vs 26 controls; tubulointerstitium 10 DKD vs 24 controls) the validation cohort [24]. Differential expression used limma [25] (FDR < 0.05, |log₂FC| > 0.585), cross-checked against an independent Welch t-test (r = 1.0). Intersecting stress-related genes (Gene Ontology, n = 484) [26] with the FerrDb ferroptosis catalogue (n = 969) [27] yielded 60 stress × ferroptosis genes.

### Machine-learning signature and bidirectional validation

The 60 genes were reduced by consensus of LASSO, SVM recursive feature elimination and random-forest importance trained in GSE30122 glomeruli, yielding a 6-gene signature. Discrimination was assessed by bidirectional cross-cohort transfer, nested cross-validation with feature selection inside each training fold, and projection of the fixed signature into GSE104948 (7 DKD vs 18 living donors) without retraining; GSE30528 (9 DKD vs 13 controls) served as a supportive check only. Bootstrap stability selection (1,000 resamples) and a pool-matched null control (200 random 60-gene sets through the identical pipeline) bounded robustness and specificity [28,29].

### Single-cell localisation

Signature-gene expression across 15 kidney cell types was queried through the CZ CELLxGENE Census [30]. Donor-level inference used the Wilson et al. kidney-cortex snRNA-seq dataset (5 type 2 diabetes vs 6 control donors) [31] and the KPMP/HuBMAP Human Kidney Atlas (53 DKD vs 65 reference donors) [32], with log1p(CP10k) normalisation, per-donor pseudobulk scoring and two-sided Wilcoxon tests, the donor as the unit of inference.

### Mendelian randomisation

For each signature gene, the lead cis-eQTL (±1 Mb; eQTL Catalogue, GTEx) [33,34] was harmonised with FinnGen R11 diabetic nephropathy [35]; single-instrument Wald ratios propagated exposure uncertainty [36,37], filtered by permutation P < 0.05 and F > 10 with Benjamini–Hochberg control. Major depressive disorder instruments [38] were tested with inverse-variance weighting and MR-Egger diagnostics; two-sample MR of four iron-homeostasis biomarkers [39] and serum urate [40] used random-effects IVW, weighted-median and MR-Egger estimators with Cochran’s Q, Egger-intercept and Steiger diagnostics [41].

### Drug repositioning and protein corroboration

The DKD glomerular signature (top 150 up- and down-regulated DEGs within the L1000-measurable space) was queried against LINCS L1000 (33,132 conditions) [42] using Fisher enrichment with FDR control; kidney protein data came from the Human Protein Atlas [43].

### Clinical utility analysis

In participants with ≥ 10 years of follow-up or earlier death, survey-weighted 10-year-mortality models (AL ≥ 3 alone, age + sex, the M3 set, M3 + AL) were compared by decision-curve analysis; a weighted Cox nomogram (age, sex, AL, eGFR, log(UACR + 1)) provided calibrated 5- and 10-year estimates (Supplementary Fig. S12).

### Software and reproducibility

R 4.5.2 and Python 3.12 were used; all scripts are openly available (see Data availability). Two-language replication gave identical point estimates for the two primary analyses.

## Results

### High allostatic load predicts mortality in the US NHANES cohort, beyond glycaemia and renal function

The analytic cohort comprised **2,011** adults with diabetes, of whom **851** died during up to 20 years of follow-up (Table 1). Decedents were older, had lower eGFR, higher UACR and higher modified AL (1.9 vs 1.6 points, P = 0.004). DKD (UACR ≥ 30 mg/g) was present in 636 participants (19.5% of survivors vs 38.3% of decedents, P < 10⁻³).

**Table 1.** Baseline characteristics of the analytic cohort by vital status.

| **Characteristic** | **Survivors (n = 1,160)** | **Decedents (n = 851)** | **P** |
|---|---|---|---|
| Age, years | 53.7 (13.2) | 66.3 (12.3) | < 0.001 |
| Female, % | 49.4 | 42.8 | 0.025 |
| BMI, kg/m<sup>2</sup> | 32.8 (7.2) | 31.3 (7.2) | < 0.001 |
| Ever smoker (≥100 lifetime cigarettes), % | 48.0 | 62.5 | < 0.001 |
| HbA1c, % (mmol/mol) | 7.1 (54) | 7.1 (54) | 0.89 |
| Fasting plasma glucose, mg/dL | 150.6 (55.5) | 156.9 (69.6) | 0.089 |
| eGFR, mL/min/1.73 m<sup>2</sup> | 94.8 (20.8) | 78.1 (25.0) | < 0.001 |
| UACR, mg/g, median (IQR) | 9.3 (5.7–23.1) | 21.1 (7.4–80.9) | < 0.001 |
| DKD (UACR ≥ 30 mg/g), % | 19.5 | 38.3 | < 0.001 |
| Modified AL score (0–7) | 1.6 (1.3) | 1.9 (1.4) | 0.004 |
| Ferritin, ng/mL | 152.2 (154.1) | 219.9 (306.4) | 0.024 |
| Serum iron, µg/dL | 85.8 (32.5) | 86.6 (34.2) | 0.63 |
| GGT, U/L | 35.8 (36.4) | 56.3 (133.8) | 0.010 |
| Uric acid, mg/dL | 5.8 (1.5) | 6.1 (1.7) | 0.004 |
| LDH, U/L | 133.4 (30.2) | 143.3 (33.7) | < 0.001 |
| Follow-up, years | 13.9 (3.4) | 8.2 (4.6) | < 0.001 |

Values are survey-weighted means (SD) or percentages except UACR (weighted median with IQR); HbA1c shown in NGSP units with IFCC units in parentheses.

AL ≥ 3/7 was independently associated with all-cause mortality (M3: HR **2.41**, 95% CI 1.81– 3.20, P = 1.2 × 10⁻⁹; HR 1.28 per point, 1.18–1.38; Fig. 1, Supplementary Table S12), with a threshold-shaped rise from AL ≥ 3 (spline non-linearity P = 1.5 × 10⁻⁹) and E-value 4.25. Cardiovascular mortality carried HR 2.30 (1.33–3.96). Associations persisted in DKD and non-DKD strata (HRs 2.26 and 2.01) without interaction (P = 0.15). Sensitivity analyses (conventional 9-component score, 2-year landmark, Fine–Gray, PHQ-9 adjustment) attenuated but did not remove the association (HRs 1.48–1.77; Supplementary Table S1); MetS analyses in Supplementary Table S17.

**Figure 1.**
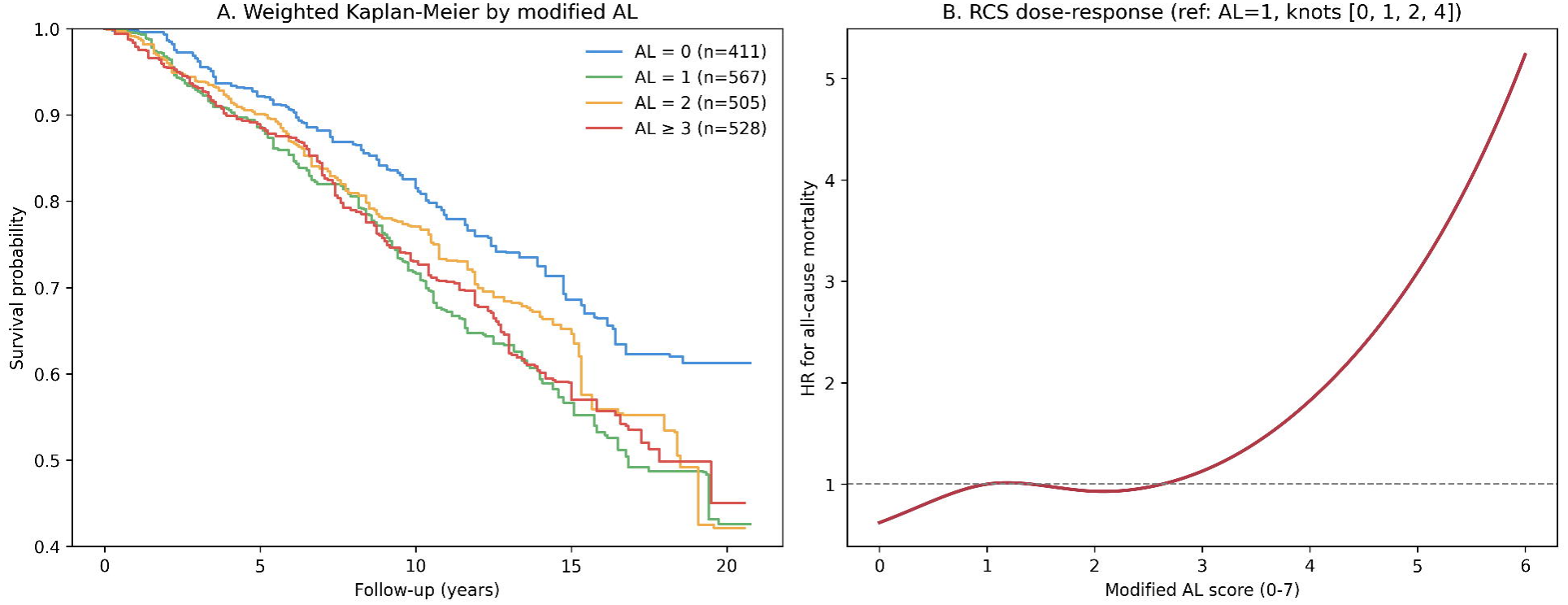
Allostatic load and mortality in diabetes. (A) Kaplan–Meier curves by modified-AL group (0/1/2/≥3 of 7). (B) Restricted cubic spline dose–response for continuous AL (survey-weighted Cox). In the fully adjusted model (M3, n = 1,465, 592 events), AL ≥ 3 vs 0 carried HR 2.41 (95% CI 1.81–3.20, P = 1.2 × 10⁻⁹) and each additional AL point carried HR 1.28 (1.18–1.38, P = 3.1 × 10⁻⁹); the spline shows a threshold-shaped rise from AL ≥ 3.

### CHARLS replication: mortality association not replicated, longitudinal eGFR decline confirmed

Of 2,318 CHARLS participants with diabetes, 1,620 had complete AL components (Supplementary Fig. S11, Supplementary Table S18); 321 died over up to 12 years, with complete-case Cox analyses in 1,594 participants (311 events). The AL–mortality association was not replicated (M3: HR **0.91**, 0.67–1.24; Fig. 4A); all seven sensitivity analyses were concordantly null (Supplementary Table S19). The null was not sex-uniform (AL × sex interaction P = 0.022): AL ≥ 3 was nominally associated with lower mortality in women (HR 0.61, 0.38–0.99) but not in men (HR 1.27, 0.87–1.86). In contrast, the longitudinal kidney endpoint replicated: among **920** participants with repeat creatinine in 2015, AL ≥ 3 was associated with eGFR decline ≥ 30% (OR **3.01**, 1.37–6.59, P = 0.006; per-point OR 1.35, 1.05–1.74), ≥ 40% decline (OR 2.75, 1.11–6.82) and incident eGFR < 60 (OR 2.34, 1.04–5.25), and with a 0.83 mL/min/1.73 m²/year steeper slope (P = 0.013), robust across unweighted and alternative-scoring analyses and unchanged by metabolic-syndrome adjustment (OR 3.49, 1.53–7.95) (Fig. 4B, Supplementary Table S20). Adjusted absolute risks from g-computation on the M3 model: the 4-year risk of ≥ 30% decline was **10.1%** with AL ≥ 3 versus **3.7%** below the threshold (risk difference **6.4** percentage points, 95% CI 1.4– 11.5; Supplementary Table S23). A restricted cubic spline showed a graded, near-monotonic dose–response across the 0–7 score range (Supplementary Fig. S13), and component-level analysis nominated high triglycerides as the leading contributor (OR 2.65, 1.18–5.98, P = 0.019; not significant after Benjamini–Hochberg correction, q = 0.13) (Supplementary Table S22). Exploratory mediation mirrored the NHANES biomarker layer: AL tracked uric acid (β = 0.21 per point, P < 0.001), uric acid tracked steeper decline (β = −0.48, P < 0.001), and the direct association attenuated (β = −0.13, P = 0.20), consistent with partial uric-acid mediation (Supplementary Table S21). Repeat creatinine was unavailable for 700 of 1,620 participants (43.2%; 12.6% died or lost before 2015, the rest attended without blood draw); missingness was AL-balanced (27.7% vs 29.5% AL ≥ 3), arguing against selective attrition.

### AL tracks iron-homeostasis and oxidative biomarkers

Per AL point, standardised coefficients were positive for GGT (+0.18), uric acid (+0.15) and LDH (+0.08), and negative for serum iron (−0.11), with higher ferritin in decedents (P = 0.024) (Supplementary Table S13; Fig. 2) – a profile consistent with a ferroptosis-permissive systemic milieu under cumulative stress.

**Figure 2.**
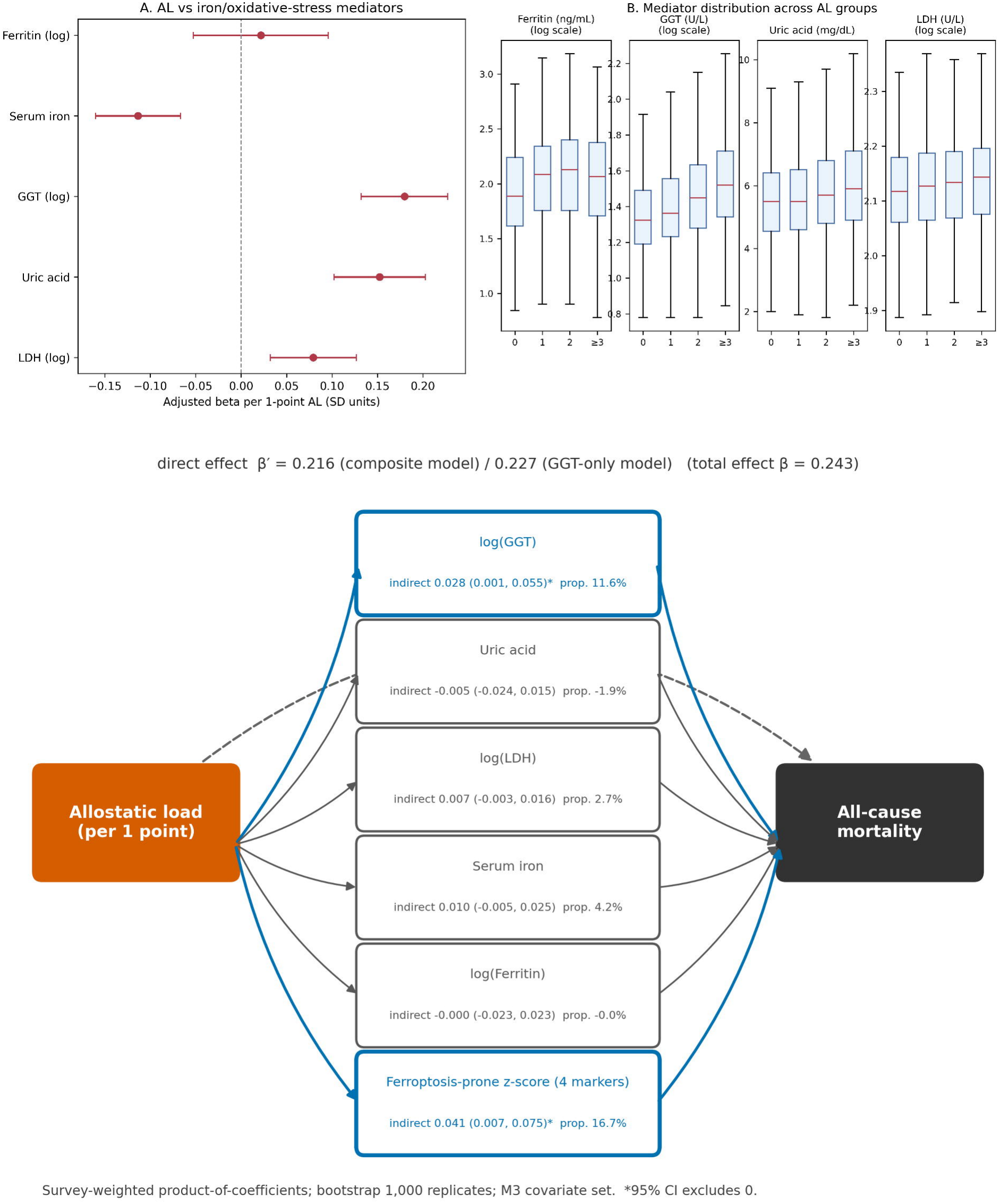
Mediator profiling and formal mediation analysis. (A) Standardised coefficients per AL point: GGT +0.18, uric acid +0.15, LDH +0.08 and serum iron −0.11; ferritin was higher in decedents than survivors (219.9 vs 152.2 ng/mL, survey-weighted P = 0.024). (B) Mediator distributions across AL groups. (C) Survey-weighted mediation analysis (product-of-coefficients, 1,000 bootstrap replicate weights, M3 covariates): the pre-specified ferroptosis-prone composite (low serum iron + high log-GGT + high uric acid + high log-LDH) mediated 16.7% of the AL–mortality association (indirect β = 0.041, 95% CI 0.007–0.075); GGT alone mediated 11.6% (0.028, 0.001–0.055); other single mediators were non-significant.

Formal mediation connected the epidemiological and molecular layers (Fig. 2C): the pre-specified ferroptosis-prone composite mediated **16.7%** of the AL–mortality association (indirect β = 0.041, 95% CI 0.007–0.075; proportion-mediated 95% CI 1.8%–31.6%), with GGT alone accounting for 11.6% and other single mediators non-significant (Supplementary Table S5).

### Glomerular ferroptosis-susceptibility footprint in DKD

In GSE96804, **1,658** genes were differentially expressed between 41 DKD and 20 control glomeruli (Supplementary Fig. S6). Canonical ferroptosis-suppressive machinery was down-regulated – **GPX4** (log₂FC −0.41), **FTH1** (−0.33), **FTL** (−0.52), **SLC3A2** (−1.05), **SAT1** (−0.61); all FDR < 0.01 – while **SLC7A11** was up-regulated (+0.36, FDR = 0.010). **ACSL4** trended upward (+0.23, FDR = 0.116) and independently predicts rapid kidney function decline in DKD [44]. Iron-sequestration loss with compensatory antiporter induction indicates a ferroptosis-susceptible glomerular state. Of the 60 stress × ferroptosis genes, 34 were FDR-significant, with positively correlated logFC across cohorts (Spearman ρ = 0.256; Supplementary Table S2).

### A 6-gene stress × ferroptosis signature: cross-cohort discrimination with a pool-matched null control

Consensus feature selection yielded a 6-gene signature: **HMOX1**, **NFE2L2**, **ATF4**, **PER1**, **IGFBP6**, **AMFR**. Cross-cohort transfer was asymmetric but consistently above chance: trained in GSE96804, the signature discriminated GSE30122 glomeruli (AUC 0.829) and tubulointerstitium (0.883); the reverse direction gave 0.684 (Fig. 3). Projection into unseen GSE104948 gave AUC **0.913** (bootstrap 95% CI 0.762–1.000; Supplementary Table S6); small GSE30528 served as a supportive check only (Supplementary Table S8). Nested cross-validation gave near-ceiling out-of-fold AUCs, expectedly optimistic at this sample size. An independently derived 7-gene set transferred more poorly (Supplementary Table S3); bootstrap stability was high within but low across cohorts (Supplementary Fig. S1, Supplementary Table S4); and pool-matched null sets achieved near-ceiling in-cohort discrimination (empirical P = 0.99), while real-signature transfer exceeded null medians but stayed within their 95% ranges (empirical P = 0.43 and 0.38; Supplementary Fig. S3). The module is therefore a cohort-anchored candidate, not a universal diagnostic (Supplementary Table S14).

**Figure 3.**
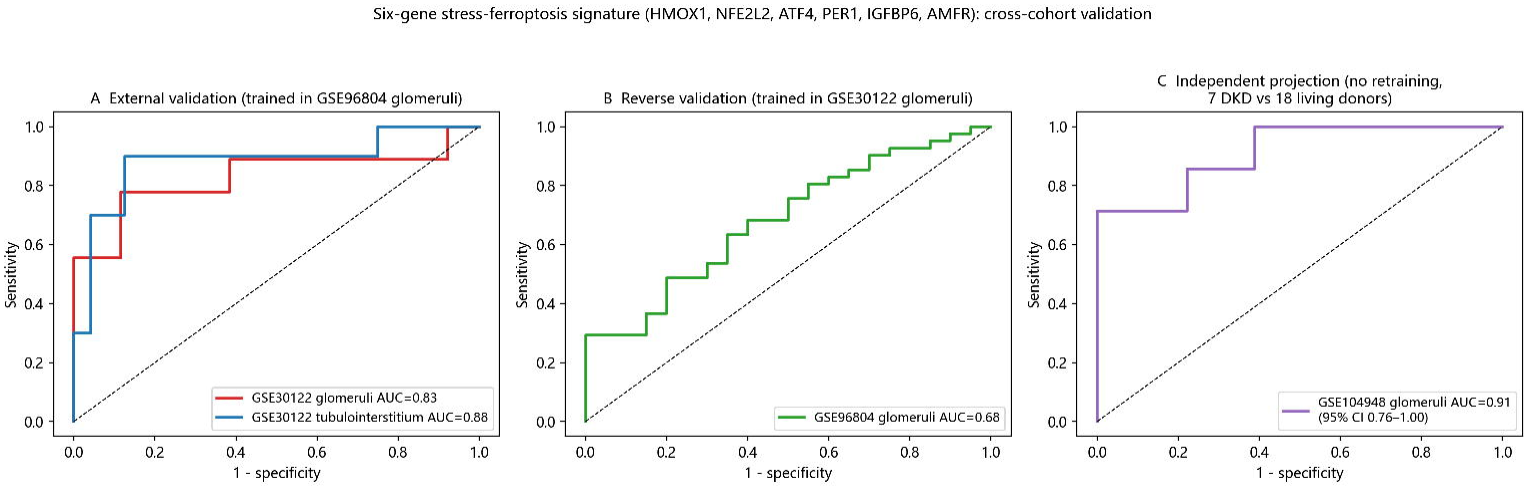
Six-gene stress × ferroptosis signature: consensus selection and bidirectional external validation. Consensus of LASSO, SVM-RFE and random-forest feature selection over 60 stress × ferroptosis genes in GSE30122 glomeruli yielded HMOX1, NFE2L2, ATF4, PER1, IGFBP6 and AMFR. Trained in GSE96804 glomeruli, the signature discriminated GSE30122 glomeruli (AUC 0.829) and tubulointerstitium (AUC 0.883); reverse-direction training (GSE30122 → GSE96804) gave AUC 0.684. Nested cross-validation (feature selection inside each training fold) gave out-of-fold AUC 1.00 (GSE30122) and 0.999 (GSE96804), reported for transparency as expectedly optimistic in cohorts of this size. Projection of the fixed signature into the independent GSE104948 glomerular cohort (7 DKD vs 18 living donors, no retraining) gave AUC 0.913 (95% bootstrap CI 0.762–1.000).

**Figure 4.**
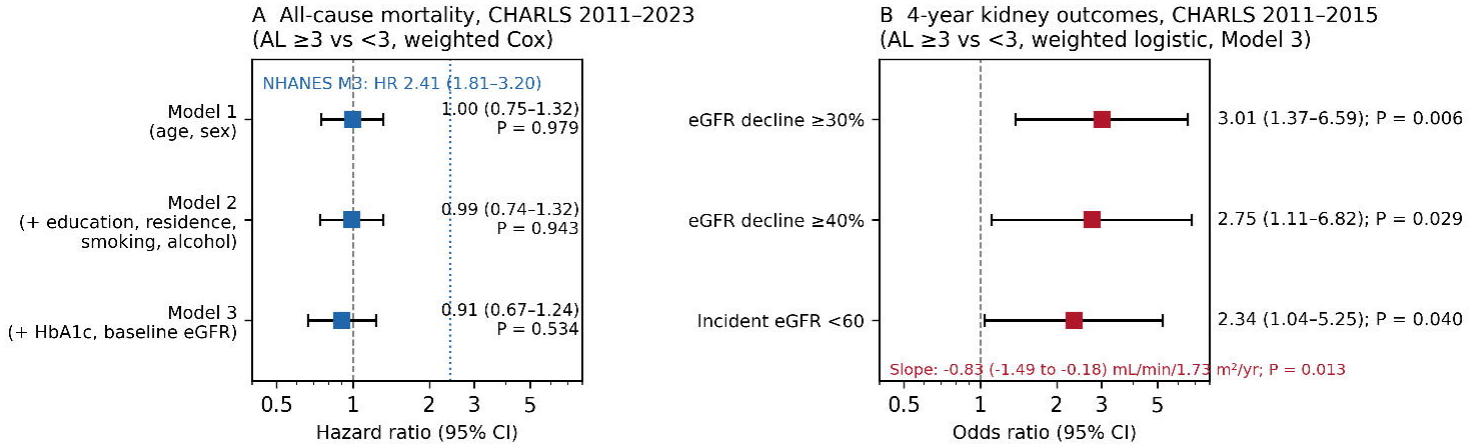
Independent replication in CHARLS (2011–2023). (A) AL ≥ 3 vs < 3 and all-cause mortality (weighted Cox models with community-clustered robust variance): the NHANES association was not replicated (Model 3 HR 0.91, 95% CI 0.67–1.24); the dotted line marks the NHANES Model 3 estimate (HR 2.41). (B) AL ≥ 3 vs < 3 and 4-year kidney outcomes among 920 participants with repeat creatinine (weighted logistic models: age, sex, education, residence, smoking, alcohol, HbA1c, baseline eGFR): eGFR decline ≥ 30% OR 3.01 (1.37– 6.59), ≥ 40% OR 2.75 (1.11–6.82), incident eGFR < 60 OR 2.34 (1.04–5.25); the continuous slope difference was −0.83 mL/min/1.73 m²/year (P = 0.013).

### The signature localises to podocytes and discriminates established DKD at the donor level

Across 15 kidney cell types in CELLxGENE [30,45], the six signature genes localised predominantly to glomerular and proximal-tubular populations, with podocyte HMOX1 and IGFBP6 shifted upward in CKD kidneys (Supplementary Fig. S7). A donor-level test in the Wilson et al. dataset (5 type 2 diabetes vs 6 controls; nephrectomy-adjacent cortex) [31] was null (podocyte P = 0.79; Supplementary Fig. S2, Supplementary Table S7), whereas the biopsy-confirmed KPMP atlas (53 DKD vs 65 reference donors) [32] was positive in podocytes (P = 0.0006) and proximal-tubule cells (P < 0.0001) (Supplementary Fig. S4, Supplementary Table S11), with largely concordant single-gene directions. The two cohorts thus support a stage-dependent interpretation: the signature discriminates established, biopsy-confirmed DKD rather than earlier-stage diabetic cortex.

### Genetic causality analyses are null

After instrument-quality filtering, only two of 12 cis-MR instruments passed (**ATF4** whole blood, **NFE2L2** kidney cortex), and both Wald ratios were null; the nominally protective HMOX1 estimate attenuated after uncertainty propagation and failed filtering (Supplementary Table S15, Supplementary Fig. S8A). Genome-wide MR of major depressive disorder was likewise null (IVW OR 0.873, 0.73–1.04), with a positive MR-Egger intercept indicating directional pleiotropy [46]. Two-sample MR of systemic iron status was null for all four biomarkers (IVW ORs 0.90–1.08), and the serum-urate test was concordantly null (OR 1.05, 0.95–1.17) (Supplementary Table S16, Supplementary Fig. S8B, Supplementary Tables S9– S10). Both genetic layers therefore agree that the iron/oxidative signal is exposure-associated rather than germline-encoded.

### Drug repositioning and protein corroboration

LINCS L1000 repositioning nominated candidates that reverse the DKD down-signature – Torin-1 (mTOR inhibition, P = 2.9 × 10⁻⁷), the CDK inhibitors dinaciclib and CGP-60474 (CDK1/2), and (+)-JQ1 (BET inhibition) – and the up-signature (radicicol, HSP90 inhibition; KIN001-043) (Supplementary Fig. S9) [47,48]. Lacking an approved-drug internal control, this analysis is hypothesis-generating. Human Protein Atlas data corroborated five of six signature genes at protein level (Supplementary Fig. S10); PER1 lacked kidney immunohistochemistry and is omitted from protein-level claims (Supplementary Note S1).

### Clinical utility: decision-curve analysis and a mortality nomogram

Among 1,334 participants with ≥ 10 years of follow-up or earlier death (432 events), adding AL to the M3 set improved the weighted C-index for 10-year mortality from 0.808 to 0.815; the full model gave the highest or near-highest net benefit across most of the 0.5–30% threshold range, and the nomogram showed acceptable decile-level calibration (Supplementary Fig. S12).

## Discussion

Principal findings. Across two nationally representative diabetic populations, cumulative physiological stress – captured by a modified allostatic-load score stripped of glycaemic and renal markers – showed a consistent organ-level but context-dependent mortality signal. In NHANES, AL independently predicted all-cause and cardiovascular mortality and tracked an iron-redistributive, pro-oxidative biomarker profile that mediated about one-sixth of the association. In CHARLS, the mortality association was not replicated, but AL independently predicted 4-year eGFR decline with a large effect size (OR ≈ 3) and a mirroring uric-acid-centred mediation pattern. DKD glomeruli displayed the molecular mirror image – depletion of GPX4 and iron-sequestration ferritins with compensatory SLC7A11 induction – and a 6-gene stress × ferroptosis signature discriminated DKD across cohorts and localised to podocytes; both genetic layers were null.

Interpretation. These layers support a coherent model: chronic stress accrues as multi-system dysregulation, reshaping systemic iron and oxidative metabolism; the metabolically primed diabetic kidney responds by up-regulating cystine import while losing antioxidant and iron-buffering capacity, lowering the threshold for ferroptotic injury – consistent with the role of Nrf2-centred antioxidant defence in chronic kidney disease [49]. The mediator profile nominates a specific route: low serum iron with high ferritin against the CRP component is the canonical output of the IL-6–hepcidin axis, by which inflammation sequesters iron [50]; concordant with the null germline iron MR, which need not capture acquired, inflammation-driven redistribution (hepcidin was not measured; the mechanism remains inferential). GGT is largely a surrogate of hepatic fat [51], and uric acid marks hyperinsulinaemia and xanthine-oxidase activity. Reverse causation is mitigated but not eliminated by the landmark analysis; residual confounding is bounded by the E-value (4.25); and the composite is best read as an iron/oxidative profile rather than a ferroptosis-specific readout.

Distinction from metabolic syndrome. AL shares adiposity, lipid and blood-pressure components with metabolic syndrome (MetS): 91.9% of participants with AL ≥ 3 met MetS criteria vs 65.4% below the threshold. The mortality association, however, was specific to AL – MetS adjustment left the estimate essentially unchanged (HR 2.62 vs 2.47), MetS itself carried no association (HR 0.85, 0.68–1.07), and no interaction was detected. AL therefore captures inflammatory and nutritional burden – CRP and hypoalbuminaemia in the NHANES battery – beyond the MetS definition.

Cross-cohort interpretation. The two cohorts diverged on mortality but converged on the kidney. The null mortality replication is tempered by the HDL-for-albumin substitution, which weakens the inflammatory–nutritional arm that carried much of the NHANES signal, and by 28% full-follow-up attrition. By contrast, the kidney endpoint – the primary organ outcome – replicated with an effect size comparable to the NHANES mortality hazard, survived baseline-eGFR and metabolic-syndrome adjustment, and showed the same uric-acid-centred mediation. Organ-level convergence across two health systems, against mortality discordance, suggests that cumulative stress tracks kidney vulnerability specifically rather than mortality generically.

Comparison with prior work. Our population-level association extends prior AL studies [6-8,52] by removing marker circularity and anchoring AL to a specific cell-death pathway; the longitudinal CHARLS replication answers transportability directly. Most directly, Li et al. [8] linked AL to prevalent CKD in the general NHANES 2015–2018 population (cross-sectional, eight-biomarker score including HbA1c and albumin); we extend this to longitudinal eGFR decline in a diabetes-restricted population with a score stripped of glycaemic and renal markers, and add a mechanistic layer from tissue to drug repositioning. The glomerular footprint corroborates experimental DKD studies [15-17] at human scale. The signature’s asymmetric transfer, bootstrap-quantified instability and pool-matched null control underline that such modules are cohort-anchored biomarker candidates; we claim no unique informativeness for the double annotation. The exploratory HMOX1 cis-MR trend is directionally consistent with the protective role of heme-oxygenase-1 in diabetic nephropathy models [53,54].

Strengths and limitations. Strengths include two nationally representative cohorts; a pre-specified longitudinal kidney endpoint; survey-design-corrected inference; two-language analytical replication; formal mediation in both cohorts; bootstrap stability assessment and a pool-matched null control reported as primary results; and integration of population, tissue, cellular, genetic and pharmacological layers. Limitations include single-baseline AL measurement with sample-dependent thresholds; interval-censored CHARLS death times; incomplete 2015 repeat creatinine (43.2%, albeit balanced by AL group); exploratory sex-stratified mortality findings not adjusted for multiplicity; HDL-for-albumin substitution; a two-point eGFR slope; cross-sectional NHANES mediators; modest microarray-era transcriptomes; single-instrument cis-MR; stage-dependent single-cell results; omission of the neuroendocrine arm of allostasis; and the computational nature of LINCS repositioning. Both cohorts predate widespread SGLT2-inhibitor and GLP-1-receptor-agonist use, so transportability to contemporary treated populations requires validation; neither cohort distinguishes type 1 from type 2 diabetes, although type 2 predominates. No experimental functional validation was performed.

Implications. The AL ≥ 3 threshold is computable from routine data (six of seven components are primary-care measurements). The replicated longitudinal signal – threefold odds of rapid eGFR decline, an adjusted 4-year absolute risk of 10.1% versus 3.7% or about one excess case per 16 patients flagged (number needed to screen) – strengthens the case for embedding an AL flag into diabetes review to trigger kidney-risk reassessment, although the modest C-index increment argues against a stand-alone mortality tool. The divergent mortality results caution against transporting the NHANES hazard across health systems without local calibration; the convergent kidney results suggest the organ-level pathway is the more portable signal. Next tests: whether AL ≥ 3 predicts UACR progression in SGLT2-inhibitor-era cohorts, and whether stress-reduction or urate-lowering interventions modify the trajectory.

## Conclusions

Cumulative physiological stress predicts longitudinal kidney function loss in diabetes across two national populations and converges on ferroptosis-susceptibility biology in the diabetic kidney; the mortality association, strong in the US cohort, did not replicate in the Chinese cohort. The 6-gene signature is a measurable, cell-localised and drug-annotated candidate module; causal mediation and functional validation remain to be established.

## List of abbreviations

AL: allostatic load
AUC: area under the receiver-operating characteristic curve
CI: confidence interval
DKD: diabetic kidney disease
eGFR: estimated glomerular filtration rate
FDR: false discovery rate
GGT: gamma-glutamyl transferase
HR: hazard ratio
LINCS: Library of Integrated Network-based Cellular Signatures
MR: Mendelian randomisation
NHANES: National Health and Nutrition Examination Survey
snRNA-seq: single-nucleus RNA sequencing
UACR: urinary albumin-to-creatinine ratio.

## Declarations

### Ethics approval and consent to participate

This study used exclusively publicly available, de-identified data; the original studies obtained ethical approval and consent as reported by the data providers. No new human or animal experiments were performed.

### Consent for publication

Not applicable.

### Availability of data and materials

All datasets analysed are publicly available: NHANES 1999–2010 and Linked Mortality Files (CDC/NCHS: https://www.cdc.gov/nchs/nhanes/ and https://www.cdc.gov/nchs/data-linkage/mortality-public.htm); CHARLS waves 1–6 (Peking University: https://charls.pku.edu.cn/); GSE96804, GSE30122, GSE104948 and GSE30528 (NCBI GEO); FerrDb; Gene Ontology; CZ CELLxGENE Census and the Wilson et al. kidney-cortex snRNA-seq dataset; the KPMP/HuBMAP Human Kidney Atlas v2 (KPMP data DOI: 10.48698/16dd-vj20); eQTL Catalogue; FinnGen R11; GWAS Catalog accessions GCST011366–GCST011369 and GCST90319906; LINCS L1000; Human Protein Atlas. All analysis code is openly available at https://github.com/Cuid11/stress-ferroptosis-DKD; the archived release corresponding to this manuscript is preserved at https://doi.org/10.5281/zenodo.24706455 (Zenodo archived release v1.4.3).

### Competing interests

The authors declare that they have no competing interests.

### Funding

This research did not receive any specific grant from funding agencies in the public, commercial, or not-for-profit sectors.

### Author contributions (CRediT)

Dong Cui: Conceptualization, Data curation, Formal analysis, Methodology, Software, Writing – original draft. Jingbin Zhang: Methodology, Data curation, Writing – review & editing. Yuan Kong: Data curation, Validation, Visualization. Xiang-Yu Ma: Supervision, Writing – review & editing. Hao Yu: Supervision, Resources, Project administration, Writing – review & editing. D.C. and J.Z. contributed equally.

## Acknowledgements.

The authors thank the participants and investigators of NHANES and CHARLS, the submitters of GSE96804 and GSE30122, the KPMP/HuBMAP investigators, and the teams maintaining FerrDb, the Gene Ontology, CZ CELLxGENE, the eQTL Catalogue, FinnGen, LINCS L1000 and the Human Protein Atlas for making their data publicly available.

## Declaration of generative AI and AI-assisted technologies in the writing process

During the preparation of this work, the authors used Kimi (Moonshot AI) to assist with language editing and analysis-code drafting. The authors reviewed and edited all content and take full responsibility for the content of the publication.

## Notes

### Competing Interest Statement

The authors have declared no competing interest.

### Author Declarations

All source data are openly available and can be located as follows: NHANES 1999-2010 with NCHS Linked Mortality File (CDC, www.cdc.gov/nchs), GEO accessions GSE96804, GSE30122 and GSE30528 (www.ncbi.nlm.nih.gov/geo), CZ CELLxGENE Census (cellxgene.cziscience.com), eQTL Catalogue, GTEx, FinnGen R11, LINCS L1000 and the Human Protein Atlas (www.proteinatlas.org). Analysis code: https://doi.org/10.5281/zenodo.24706455

### Summary of Updates

This version adds an independent replication cohort and longitudinal kidney outcomes. Main changes: (1) Title, abstract and conclusions updated to reflect the broadened scope. (2) A replication cohort from CHARLS 2011-2023 (1,620 Chinese adults with diabetes) was added: the mortality association was not replicated (HR 0.91, 0.67-1.24), but high allostatic load predicted 4-year kidney endpoints, including eGFR decline of 30% or more (OR 3.01, 1.37-6.59), 40% or more (OR 2.75, 1.11-6.82), incident eGFR below 60 (OR 2.34, 1.04-5.25) and faster eGFR slope (-0.83 mL/min/1.73 m2/yr). (3) Sensitivity analyses added: adjustment for metabolic syndrome components, sex-interaction analysis (interaction P = 0.022), and uric-acid mediation. (4) The surrogate-endpoint citation was updated to the NKF-FDA-EMA workshop report. (5) Figures 4 and the graphical abstract were revised; supplementary tables S19-S23 and figures S11-S13 were added. (6) Formatting was standardised throughout.

