## Supplementary Material for "Allostatic load, longitudinal kidney decline and ferroptosis susceptibility in diabetes: two-cohort evidence integrated with kidney multi-omics"

**Additional file 1**

Dong Cui, Jingbin Zhang, Yuan Kong, Xiang-Yu Ma, Hao Yu. Correspondence: yuhao198005@sina.com; mxy19890204@126.com

Contents: Supplementary Table S1 (sensitivity analyses of the AL–mortality association); Supplementary Table S2 (cross-cohort differential expression of the 60 stress × ferroptosis genes); Supplementary Table S3 (independently derived GSE96804 7-gene signature and cross-cohort performance); Supplementary Table S4 (bootstrap stability selection frequencies); Supplementary Table S5 (survey-weighted mediation analysis, full results); Supplementary Table S6 (independent projection validation in GSE104948); Supplementary Table S7 (donor-level single-cell test in Wilson et al. 2022 snRNA-seq); Supplementary Table S8 (supportive projection in the small GSE30528 cohort, with caveat); Supplementary Table S9 (per-instrument harmonised statistics for the iron-status two-sample MR); Supplementary Table S10 (per-instrument harmonised statistics for the serum-urate two-sample MR); Supplementary Table S11 (donor-level single-cell test in the KPMP/CELLxGENE biopsy-confirmed DKD snRNA-seq atlas); Supplementary Table S12 (survey-weighted Cox models for all-cause mortality); Supplementary Table S13 (standardised association of biomarkers with the AL score); Supplementary Table S14 (cross-cohort expression of the 6-gene signature); Supplementary Table S15 (cis-Mendelian randomisation of signature-gene expression); Supplementary Table S16 (two-sample Mendelian randomisation of iron-homeostasis biomarkers); Supplementary Table S17 (sensitivity to metabolic-syndrome adjustment); Supplementary Table S18 (baseline characteristics of the CHARLS replication cohort); Supplementary Table S19 (all Cox models for all-cause mortality in CHARLS); Supplementary Table S20 (four-year kidney outcomes in CHARLS); Supplementary Note S1 (protein-level evidence caveat for PER1). Supplementary Table S21 (exploratory uric-acid mediation of the AL–eGFR-slope association in CHARLS); Supplementary Table S22 (component-level analysis of the AL score in CHARLS); Supplementary Table S23 (g-computation adjusted absolute risks for the CHARLS kidney endpoints). Supplementary Figures S1–S10 are provided as separate PNG files (Supplementary_Fig_S1–S10); Supplementary Figures S11 (CHARLS flow diagram), S12 (clinical utility, relocated from the main text) and S13 (CHARLS dose–response) are embedded below.

**Supplementary Table S1. Sensitivity analyses of the association between allostatic load (AL ≥ 3/7) and all-cause mortality**

| **Analysis** | **Model** | **N / events** | **Effect estimate (95% CI)** | **P** |
| --- | --- | --- | --- | --- |
| S1. Conventional 9-component AL score (AL ≥ 4/9) | Cox (survey-weighted) | 1,465 / 592 | 1.67 (1.23–2.27) | 0.001 |
| S2. Landmark analysis excluding deaths in first 2 years | Cox (survey-weighted) | 1,399 / 526 | 1.77 (1.37–2.29) | 1.1 × 10⁻⁵ |
| S3. Cardiovascular mortality, competing-risk model | Fine–Gray (cmprsk) | — | sHR 1.48 (1.07–2.03) | 0.017 |
| S4. Additional adjustment for PHQ-9 depressive symptoms | Cox (survey-weighted) | 1,024 / 334 | 1.75 (1.27–2.43) | 7.1 × 10⁻⁴ |
| S4 (auxiliary). Association of AL with PHQ-9 score | Linear regression (adj. age, sex) | 1,204 | β = 0.13 | 0.30 |
| S4 (auxiliary). Depression (PHQ-9 ≥ 10) → all-cause mortality | Cox (survey-weighted) | 1,024 / 334 | 1.43 (0.96–2.12) | 0.078 |

*All analyses use the M3 covariate set (age, sex, education, poverty–income ratio, smoking, alcohol use, HbA1c, eGFR) unless otherwise stated. The primary M3 estimate is reported in main-text Table 2 (HR 2.41, 95% CI 1.81–3.20). PHQ-9 was available only in NHANES 2005–2010 cycles.*

**Supplementary Table S2. Cross-cohort differential expression of the 60 stress × ferroptosis intersection genes**

| **Gene** | **log2FC GSE96804 glom** | **FDR GSE96804 glom** | **log2FC GSE30122 glom** | **FDR GSE30122 glom** | **log2FC GSE30122 tubint** | **FDR GSE30122 tubint** |
| --- | --- | --- | --- | --- | --- | --- |
| ACTL6A | +0.217 | 3.59e-01 | -0.101 | 6.27e-01 | +0.947 | 1.49e-02 |
| AIFM2 | -0.160 | 1.32e-03 | — | — | — | — |
| AKR1C3 | -0.326 | 5.60e-02 | +0.258 | 4.02e-01 | -0.359 | 4.46e-01 |
| ALOX5 | +0.166 | 2.87e-01 | +0.604 | 4.50e-01 | +3.761 | 8.65e-10 |
| AMFR | -0.150 | 1.05e-01 | +0.647 | 1.25e-01 | +0.420 | 4.92e-01 |
| ATF4 | -0.070 | 4.09e-01 | -0.365 | 2.92e-02 | +0.200 | 3.10e-01 |
| ATF6 | -0.191 | 9.00e-03 | +0.286 | 3.57e-02 | -0.063 | 7.24e-01 |
| ATM | +0.376 | 1.46e-05 | +0.166 | 4.92e-01 | +0.845 | 4.41e-03 |
| BMP4 | -0.055 | 5.19e-01 | -0.049 | 8.67e-01 | -0.019 | 9.50e-01 |
| CEBPG | +0.129 | 1.05e-02 | -0.253 | 3.31e-01 | +0.000 | 9.99e-01 |
| CREB3 | -0.101 | 2.27e-01 | -0.082 | 7.46e-01 | +0.256 | 2.25e-01 |
| CTNNB1 | +0.121 | 1.45e-02 | +0.434 | 7.26e-02 | +0.677 | 6.69e-02 |
| DNAJB6 | +0.004 | 9.54e-01 | -0.481 | 1.15e-03 | +0.261 | 1.20e-01 |
| EGFR | -0.553 | 9.47e-05 | +0.172 | 1.30e-01 | -0.406 | 3.90e-03 |
| EIF2AK3 | -0.036 | 6.62e-01 | -0.563 | 1.36e-02 | +0.525 | 2.63e-01 |
| EP300 | +0.141 | 5.18e-03 | -0.257 | 2.38e-01 | +0.318 | 1.04e-01 |
| FOXM1 | +0.128 | 3.87e-03 | +0.112 | 3.69e-01 | -0.096 | 5.50e-01 |
| FZD7 | -0.309 | 3.10e-02 | -0.580 | 1.08e-01 | +1.600 | 3.32e-04 |
| GATA3 | -0.280 | 2.13e-01 | +0.404 | 7.50e-02 | +0.349 | 1.31e-01 |
| GCH1 | -0.252 | 4.66e-02 | +0.041 | 9.16e-01 | -0.898 | 6.72e-02 |
| GOT1 | -0.825 | 5.13e-06 | +0.302 | 4.74e-01 | -0.528 | 1.45e-01 |
| GSK3B | -0.001 | 9.93e-01 | +0.323 | 1.66e-01 | +0.357 | 1.61e-01 |
| GSTP1 | -0.241 | 2.37e-04 | +0.275 | 3.77e-01 | +0.422 | 1.42e-01 |
| HDAC3 | +0.118 | 4.83e-02 | +0.252 | 6.94e-02 | +0.154 | 3.24e-01 |
| HIF1A | +0.595 | 1.60e-03 | +0.316 | 6.45e-02 | +0.415 | 1.66e-01 |
| HMGB1 | +0.413 | 1.95e-12 | +0.001 | 9.97e-01 | +0.378 | 5.74e-02 |
| HMOX1 | -0.195 | 2.18e-01 | +1.428 | 9.93e-05 | -0.315 | 4.75e-01 |
| HRAS | -0.186 | 5.52e-04 | -0.439 | 2.79e-01 | +0.238 | 3.36e-01 |
| HSF1 | -0.291 | 1.90e-06 | +0.156 | 1.69e-01 | -0.264 | 5.06e-02 |
| HSPA5 | -0.477 | 5.12e-04 | -0.343 | 3.25e-01 | +1.163 | 3.06e-03 |
| IGF1R | -0.363 | 5.40e-03 | -0.045 | 6.94e-01 | -0.273 | 1.44e-02 |
| IGFBP6 | +1.130 | 4.70e-05 | +0.773 | 3.22e-04 | +0.778 | 3.18e-02 |
| IL1B | -0.547 | 8.80e-05 | +0.145 | 5.60e-01 | +0.296 | 2.80e-01 |
| IL6 | -0.013 | 8.51e-01 | -0.160 | 4.99e-01 | +0.077 | 6.98e-01 |
| JUN | -1.245 | 2.51e-11 | -0.008 | 9.71e-01 | -0.239 | 5.12e-01 |
| KLF2 | -0.623 | 4.08e-03 | -0.571 | 1.63e-01 | +0.638 | 7.39e-02 |
| KMT5A | +0.063 | 1.89e-01 | +0.066 | 5.90e-01 | -0.252 | 3.83e-03 |
| LRRK2 | -0.048 | 7.47e-01 | — | — | — | — |
| MAP3K7 | +0.312 | 1.05e-06 | +0.201 | 3.73e-01 | +0.698 | 3.09e-02 |
| MAPK1 | -0.131 | 3.96e-02 | +0.247 | 1.65e-02 | +0.059 | 7.17e-01 |
| MAPK3 | -0.206 | 1.34e-03 | +0.203 | 9.26e-02 | -0.190 | 2.55e-01 |
| MAPK8 | +0.075 | 2.71e-01 | +0.009 | 9.64e-01 | -0.458 | 6.95e-03 |
| MEN1 | +0.044 | 1.95e-01 | +0.088 | 5.98e-01 | -0.063 | 7.52e-01 |
| MTOR | +0.029 | 6.15e-01 | +0.190 | 2.78e-01 | -0.382 | 4.43e-03 |
| MUC1 | +0.025 | 9.68e-01 | +0.695 | 9.40e-03 | +0.459 | 2.75e-01 |
| MYC | +0.096 | 4.35e-01 | +0.311 | 5.37e-01 | +1.045 | 6.21e-04 |
| NFE2L2 | -0.021 | 7.45e-01 | -0.756 | 2.75e-04 | +0.870 | 5.37e-02 |
| NUPR1 | -0.592 | 1.06e-04 | -0.432 | 1.41e-01 | +0.060 | 8.81e-01 |
| PDE4B | -0.478 | 7.86e-06 | +0.062 | 6.40e-01 | -0.023 | 8.51e-01 |
| PER1 | -0.577 | 1.04e-04 | -0.729 | 1.61e-04 | -0.844 | 3.63e-04 |
| PRMT1 | -0.309 | 3.56e-02 | +0.090 | 8.41e-01 | +0.407 | 2.46e-01 |
| REST | +0.012 | 8.46e-01 | -0.297 | 3.51e-02 | +0.832 | 5.89e-03 |
| SIRT1 | +0.161 | 3.30e-02 | -0.613 | 5.63e-03 | +0.441 | 2.02e-01 |
| SNCA | -0.272 | 1.16e-01 | -0.668 | 2.76e-02 | +0.229 | 2.60e-01 |
| SPI1 | -0.164 | 2.22e-01 | +0.183 | 1.71e-01 | -0.349 | 1.55e-02 |
| TGFB2 | +1.072 | 8.21e-05 | +0.136 | 5.01e-01 | +1.096 | 2.22e-04 |
| TNF | +0.188 | 2.57e-01 | +0.238 | 5.95e-02 | -0.173 | 1.08e-01 |
| TP53 | +0.388 | 9.31e-03 | +0.480 | 3.02e-03 | +0.466 | 2.50e-01 |
| YY1 | -0.025 | 6.50e-01 | -0.199 | 1.85e-01 | -0.213 | 1.64e-01 |
| ZFP36 | -3.293 | 6.08e-13 | -0.422 | 2.05e-01 | -0.413 | 2.93e-01 |

*Differential expression (DKD vs control) by limma; ‘—’ indicates the gene was not measured/comparable on that platform. 58 of the 60 genes were comparable across GSE96804 and GSE30122; 35 showed directionally concordant changes, and logFC values correlated positively across cohorts (Spearman ρ = 0.256). 32 genes were FDR-significant in GSE96804 glomeruli.*

**Supplementary Table S3. Platform-dependent instability of consensus feature selection**

| **Signature** | **Training cohort** | **Genes** |
| --- | --- | --- |
| SIG6 (carried forward) | GSE30122 glomeruli | HMOX1, NFE2L2, ATF4, PER1, IGFBP6, AMFR |
| SIG7 (not carried forward) | GSE96804 glomeruli | CTNNB1, EGFR, HMGB1, HSF1, JUN, PDE4B, ZFP36 |

| **Signature** | **Evaluation (train → test)** | **AUC** |
| --- | --- | --- |
| SIG6 | 96804->30122glom | 0.829 |
| SIG6 | 96804->30122tub | 0.883 |
| SIG6 | 30122glom->96804 | 0.684 |
| SIG7 | 96804->30122glom | 0.449 |
| SIG7 | 96804->30122tub | 0.854 |
| SIG7 | 30122glom->96804 | 0.445 |

*Cross-cohort transfer AUCs. The identical consensus pipeline (LASSO ∩ SVM-RFE ∩ random forest) trained independently in GSE96804 yielded a non-overlapping 7-gene set with poorer cross-cohort discrimination; the GSE30122-derived 6-gene module was retained on the basis of superior cross-cohort performance.*

**Supplementary Table S4. Bootstrap stability selection frequencies (1,000 class-stratified resamples per cohort)**

| **Gene** | **Selection frequency GSE96804 glomeruli** | **Selection frequency GSE30122 glomeruli** |
| --- | --- | --- |
| PER1 | 0.142 | 0.752 |
| NUPR1 | 0.14 | 0.181 |
| CTNNB1 | 0.132 | 0.078 |
| EGFR | 0.194 | 0.075 |
| IL1B | 0.072 | 0.18 |
| HSF1 | 0.383 | 0.061 |
| HIF1A | 0.044 | 0.206 |
| AKR1C3 | 0.04 | 0.111 |
| HRAS | 0.084 | 0.033 |
| GOT1 | 0.26 | 0.033 |
| HDAC3 | 0.032 | 0.046 |
| FZD7 | 0.031 | 0.065 |
| ATM | 0.163 | 0.023 |
| HSPA5 | 0.026 | 0.019 |
| HMOX1 | 0.017 | 0.92 |
| TGFB2 | 0.016 | 0.043 |
| PDE4B | 0.681 | 0.014 |
| MAPK3 | 0.013 | 0.075 |
| CEBPG | 0.013 | 0.124 |
| ZFP36 | 1.0 | 0.01 |
| FOXM1 | 0.057 | 0.01 |
| IGFBP6 | 0.006 | 0.821 |
| EP300 | 0.005 | 0.049 |
| TP53 | 0.005 | 0.329 |
| MAP3K7 | 0.389 | 0.003 |
| MEN1 | 0.003 | 0.008 |
| GATA3 | 0.002 | 0.036 |
| GCH1 | 0.011 | 0.001 |
| SPI1 | 0.001 | 0.003 |
| PRMT1 | 0.005 | 0.001 |
| REST | 0.001 | 0.154 |
| KLF2 | 0.004 | 0.001 |
| GSTP1 | 0.505 | 0.001 |
| MTOR | 0.001 | 0.005 |
| JUN | 0.923 | 0.001 |
| DNAJB6 | 0.0 | 0.204 |
| ALOX5 | 0.0 | 0.001 |
| AIFM2 | 0.0 | 0.0 |
| ACTL6A | 0.0 | 0.004 |
| AMFR | 0.0 | 0.277 |
| ATF6 | 0.0 | 0.071 |
| ATF4 | 0.0 | 0.525 |
| BMP4 | 0.003 | 0.0 |
| CREB3 | 0.0 | 0.001 |
| HMGB1 | 0.999 | 0.0 |
| GSK3B | 0.0 | 0.055 |
| EIF2AK3 | 0.0 | 0.038 |
| KMT5A | 0.0 | 0.009 |
| IGF1R | 0.001 | 0.0 |
| IL6 | 0.0 | 0.0 |
| LRRK2 | 0.0 | 0.0 |
| MAPK1 | 0.0 | 0.043 |
| MAPK8 | 0.0 | 0.001 |
| MYC | 0.0 | 0.017 |
| NFE2L2 | 0.0 | 0.928 |
| MUC1 | 0.0 | 0.067 |
| SIRT1 | 0.0 | 0.159 |
| SNCA | 0.0 | 0.022 |
| TNF | 0.0 | 0.027 |
| YY1 | 0.0 | 0.021 |

*Per-gene frequency of selection by the three-algorithm consensus (LASSO ∩ SVM-RFE ∩ random forest, ≥2/3 vote) across 1,000 bootstrap resamples within each cohort. No gene exceeded 50% in both cohorts; the 6-gene signature members showed 27.7–92.8% re-selection in the training cohort (GSE30122) but ≤14.2% in GSE96804.*

**Supplementary Table S5. Survey-weighted mediation analysis of iron/oxidative biomarkers (AL → mediator → all-cause mortality)**

| **Mediator** | **N** | **Events** | **a-path β** | **b-path β** | **Indirect effect (95% CI)** | **Proportion mediated (95% CI)** |
| --- | --- | --- | --- | --- | --- | --- |
| log(GGT) | 1465 | 592 | 0.1266 | 0.2217 | 0.028 (0.001, 0.055) | 11.6% (0.2, 22.9) |
| Uric acid | 1465 | 592 | 0.2325 | -0.0197 | -0.005 (-0.024, 0.015) | -1.9% (-10.2, 6.5) |
| log(LDH) | 1462 | 590 | 0.0150 | 0.4339 | 0.007 (-0.003, 0.016) | 2.7% (-1.4, 6.8) |
| Serum iron | 1464 | 591 | -3.4838 | -0.0029 | 0.010 (-0.005, 0.025) | 4.2% (-2.3, 10.7) |
| log(Ferritin) | 289 | 123 | -0.0087 | 0.0155 | -0.000 (-0.023, 0.023) | -0.0% (-7.8, 7.7) |
| Ferroptosis-prone z-score (4 markers) | 1462 | 590 | 0.1240 | 0.3267 | 0.041 (0.007, 0.075) | 16.7% (1.8, 31.6) |
| Ferroptosis-prone z-score (5 markers) | 289 | 123 | 0.1299 | -0.0096 | -0.001 (-0.149, 0.147) | -0.4% (-47.3, 46.5) |

*Survey-weighted product-of-coefficients with 1,000 bootstrap replicate weights; M3 covariate set. The 4-marker composite pre-specifies directions (low serum iron, high log-GGT, high uric acid, high log-LDH); the 5-marker variant adds log-ferritin and is restricted to the ferritin-available subset.*

**Supplementary Table S6. Independent projection validation in GSE104948 (ERCB glomeruli, Brainarray ENTREZG CDF)**

| **Gene** | **log₂FC GSE30122 glom** | **Mean difference GSE104948 (DKD − LD)** | **Direction** | **Single-gene AUC** | **Wilcoxon P** |
| --- | --- | --- | --- | --- | --- |
| HMOX1 | +1.428 | +0.700 | concordant | 0.762 | 0.047 |
| NFE2L2 | −0.756 | −0.027 | concordant | 0.492 | 0.976 |
| PER1 | −0.729 | −1.028 | concordant | 0.960 | 1.0 × 10⁻⁴ |
| IGFBP6 | +0.773 | +1.910 | concordant | 1.000 | < 10⁻⁴ |
| AMFR | +0.647 | −0.083 | discordant | 0.429 | 0.615 |
| ATF4 | — | — | not projectable (absent from Brainarray ENTREZG annotation) | — | — |

*Fixed 6-gene signature projected without retraining into GSE104948 (7 DKD vs 18 living-donor glomeruli); direction-corrected z-score AUC = 0.913 (95% bootstrap CI 0.762–1.000); sensitivity projection using GSE96804-derived signs gave AUC = 0.825. Signs for the direction correction were taken from the GSE30122 glomerular differential-expression analysis.*

**Supplementary Table S7. Donor-level single-cell test in Wilson et al. 2022 kidney-cortex snRNA-seq (5 T2DM vs 6 control donors)**

| **Cell type** | **Gene** | **T2DM donor median** | **Control donor median** | **Wilcoxon P** | **n T2DM donors** | **n control donors** |
| --- | --- | --- | --- | --- | --- | --- |
| Podocyte | HMOX1 | 0.0 | 0.0 | 1.0 | 5 | 6 |
| Podocyte | NFE2L2 | 0.652 | 0.679 | 0.9307 | 5 | 6 |
| Podocyte | ATF4 | 0.271 | 0.253 | 0.4286 | 5 | 6 |
| Podocyte | PER1 | 0.579 | 0.554 | 0.7922 | 5 | 6 |
| Podocyte | IGFBP6 | 0.0 | 0.0 | 0.8923 | 5 | 6 |
| Podocyte | AMFR | 0.17 | 0.212 | 0.7922 | 5 | 6 |
| Podocyte | sig_score | 0.139 | -0.004 | 0.7922 | 5 | 6 |
| PT | HMOX1 | 0.056 | 0.111 | 0.4286 | 5 | 6 |
| PT | NFE2L2 | 0.652 | 0.823 | 0.329 | 5 | 6 |
| PT | ATF4 | 0.26 | 0.31 | 0.6623 | 5 | 6 |
| PT | PER1 | 0.229 | 0.444 | 0.329 | 5 | 6 |
| PT | IGFBP6 | 0.005 | 0.005 | 0.9266 | 5 | 6 |
| PT | AMFR | 0.229 | 0.191 | 0.4286 | 5 | 6 |
| PT | sig_score | 0.034 | -0.135 | 0.4286 | 5 | 6 |

*Per-donor pseudobulk of log1p(CP10k)-normalised expression; ‘sig_score’ is the direction-corrected signature score per donor (GSE30122 glomerular direction signs). Two-sided Wilcoxon rank-sum tests across donors (donor = unit of inference). No gene or the composite score differed significantly; podocyte detection of HMOX1 and IGFBP6 was near-zero in this dataset (medians 0.000), and T2DM donors lacked histologically established DKD (nephrectomy-adjacent cortex), an earlier disease stage than the biopsy cohorts.*

**Supplementary Table S8. Supportive projection validation in GSE30528 (same platform as GSE30122)**

| **Gene** | **log2FC GSE30122 glom** | **Mean difference GSE30528 (DKD - CTRL)** | **Direction** | **Single-gene AUC** | **Wilcoxon P** |
| --- | --- | --- | --- | --- | --- |
| HMOX1 | 1.428 | 1.349 | concordant | 0.803 | 0.019 |
| NFE2L2 | -0.756 | -0.69 | concordant | 0.137 | 0.005 |
| ATF4 | -0.365 | -0.274 | concordant | 0.239 | 0.045 |
| PER1 | -0.729 | -0.805 | concordant | 0.077 | 0.0011 |
| IGFBP6 | 0.773 | 0.829 | concordant | 0.897 | 0.0021 |
| AMFR | 0.647 | 0.723 | concordant | 0.667 | 0.2 |

*Fixed 6-gene signature projected without retraining into GSE30528 (9 DKD vs 13 control glomeruli, Affymetrix GPL571 – the same platform as the GSE30122 training cohort); direction-corrected z-score AUC = 1.000, with all six genes directionally concordant with GSE30122. Because of the very small sample size and potential partial sample overlap with GSE30122 on the same platform, this cohort is reported for transparency and completeness but is NOT counted as independent validation; the independent third-cohort test is GSE104948 (Supplementary Table S6).*

**Supplementary Table S9. Two-sample MR of iron-homeostasis biomarkers vs FinnGen R11 diabetic nephropathy (per-instrument harmonised statistics)**

| **Exposure** | **rsID** | **Gene** | **Effect allele** | **Other allele** | **Exposure beta (SD)** | **Exposure SE** | **Exposure P** | **Outcome beta (log OR)** | **Outcome SE** | **Outcome P** | **F statistic** |
| --- | --- | --- | --- | --- | --- | --- | --- | --- | --- | --- | --- |
| Iron | rs2228145 | IL6R | C | A | 0.026 | 0.004082 | 8.42e-11 | 0.0352653 | 0.0228718 | 0.123 | 40.56959714390037 |
| Iron | rs13007705 | ERFE | T | C | 0.029 | 0.004082 | 2.01e-12 | 0.0153003 | 0.0214991 | 0.477 | 50.471939642041725 |
| Iron | rs7630745 | LRIG1 | C | T | 0.025 | 0.004082 | 2.09e-09 | 0.00116997 | 0.0225105 | 0.959 | 37.50887309902031 |
| Iron | rs9399136 | MYB | C | T | 0.057 | 0.004337 | 1.08e-36 | 0.0233937 | 0.0220731 | 0.289 | 172.73123057737263 |
| Iron | rs12718598 | IKZF1 | C | T | 0.027 | 0.003827 | 3.69e-11 | -0.0268341 | 0.0212671 | 0.207 | 49.774923803058165 |
| Iron | rs57659670 | DUOX2 | C | T | -0.042 | 0.007143 | 1.08e-08 | -0.0715093 | 0.0414136 | 0.0842 | 34.57301706548817 |
| Iron | rs77262773 | ABCA5 | T | C | 0.081 | 0.014031 | 9.54e-10 | -0.0443271 | 0.132307 | 0.738 | 33.32673655955344 |
| Iron | rs2005682 | HAMP | T | A | -0.029 | 0.004337 | 2.37e-11 | -0.00235181 | 0.0246982 | 0.924 | 44.71128498478621 |
| Iron | rs4854760 | RAB6B | G | A | 0.053 | 0.004592 | 5.67e-33 | 0.0286358 | 0.0229267 | 0.212 | 133.21342070439124 |
| Iron | rs1799945 | HFE | G | C | 0.17 | 0.005102 | 1.26e-187 | 0.0126856 | 0.0332197 | 0.703 | 1110.2401637715654 |
| Iron | rs1800562 | HFE | A | G | 0.27 | 0.007653 | 3.66e-276 | -0.0688694 | 0.0553463 | 0.213 | 1244.6983150933809 |
| Iron | rs7385804 | TFR2 | C | A | -0.057 | 0.004082 | 9.42e-43 | -0.0310026 | 0.0209965 | 0.14 | 194.9861259179472 |
| Iron | rs855791 | TMPRSS6 | A | G | -0.17 | 0.005102 | 1.00e-300 | 0.0116852 | 0.0219295 | 0.594 | 1110.2401637715654 |
| Ferritin | rs75965181 | WNT4 | A | T | -0.12 | 0.01097 | 3.70e-26 | -0.0322697 | 0.0949224 | 0.734 | 119.66006569669996 |
| Ferritin | rs10801913 | VANGL1 | A | G | 0.024 | 0.003827 | 2.63e-10 | -0.0242067 | 0.0227536 | 0.287 | 39.32833485673732 |
| Ferritin | rs6025 | F5 | T | C | 0.15 | 0.012755 | 6.93e-37 | -0.0986927 | 0.0763247 | 0.196 | 138.2998127881534 |
| Ferritin | rs551459670 | IARS2 | A | G | 0.14 | 0.020409 | 1.28e-13 | 0.0466752 | 0.188502 | 0.804 | 47.05574135010859 |
| Ferritin | rs1260326 | GCKR | T | C | 0.025 | 0.003571 | 1.48e-12 | -0.00115655 | 0.0220774 | 0.958 | 49.01176211713874 |
| Ferritin | rs6757653 | WDR43 | T | C | 0.032 | 0.003827 | 9.34e-16 | 0.0381006 | 0.0240146 | 0.113 | 69.91703974531077 |
| Ferritin | rs1250259 | FN1 | T | A | -0.024 | 0.003827 | 1.84e-10 | 0.0550535 | 0.0254741 | 0.0307 | 39.32833485673732 |
| Ferritin | rs34216132 | STAB1 | C | G | 0.17 | 0.028062 | 3.50e-09 | 0.579289 | 0.362113 | 0.11 | 36.69953843054011 |
| Ferritin | rs1131262 | RYK | T | C | -0.032 | 0.005357 | 6.66e-09 | -0.0469001 | 0.0301492 | 0.12 | 35.68261415849193 |
| Ferritin | rs36184164 | VEGFA | G | T | 0.036 | 0.005357 | 6.46e-12 | 0.0104382 | 0.035819 | 0.771 | 45.16080854434134 |
| Ferritin | rs2529440 | NOD1 | T | C | -0.035 | 0.003316 | 4.60e-23 | 0.0149458 | 0.0212774 | 0.482 | 111.40560589371128 |
| Ferritin | rs4841429 | RP1L1 | G | A | 0.06 | 0.006378 | 8.21e-21 | 0.0307418 | 0.0370625 | 0.407 | 88.49800304256132 |
| Ferritin | rs13253974 | SLC25A37 | A | G | 0.024 | 0.003827 | 2.51e-11 | 0.00763238 | 0.0229556 | 0.74 | 39.32833485673732 |
| Ferritin | rs7865362 | B4GALT1 | T | C | 0.025 | 0.003571 | 1.03e-11 | -0.00676981 | 0.0222899 | 0.761 | 49.01176211713874 |
| Ferritin | rs17476364 | HK1 | C | T | 0.043 | 0.005612 | 3.57e-14 | 0.0305704 | 0.0453033 | 0.5 | 58.70858139746363 |
| Ferritin | rs12419620 | TH | G | T | -0.031 | 0.004592 | 3.43e-11 | 0.00469622 | 0.0298445 | 0.875 | 45.57426034066215 |
| Ferritin | rs12807014 | FNBP4 | C | T | -0.029 | 0.003827 | 2.72e-13 | 0.0491708 | 0.0251465 | 0.0505 | 57.42210002520154 |
| Ferritin | rs4938939 | MS4A7 | A | G | 0.022 | 0.003827 | 3.01e-09 | 0.0270611 | 0.0248642 | 0.276 | 33.04672581711956 |
| Ferritin | rs996347 | EGLN3 | C | T | 0.049 | 0.003571 | 2.99e-41 | -0.027738 | 0.0220123 | 0.208 | 188.28358534920017 |
| Ferritin | rs57659670 | DUOX2 | C | T | -0.14 | 0.007653 | 1.05e-113 | -0.0715093 | 0.0414136 | 0.0842 | 334.6513988454083 |
| Ferritin | rs3743171 | DPP8 | T | A | -0.024 | 0.004337 | 2.92e-08 | -0.0118877 | 0.0238935 | 0.619 | 30.622711238093764 |
| Ferritin | rs9921222 | AXIN1 | C | T | 0.025 | 0.003571 | 1.09e-12 | 0.012962 | 0.0208528 | 0.534 | 49.01176211713874 |
| Ferritin | rs3747602 | ZNF500 | G | T | 0.021 | 0.003571 | 2.47e-09 | 0.045332 | 0.0216816 | 0.0365 | 34.5826993498531 |
| Ferritin | rs535064984 | ASGR1 | C | T | 0.23 | 0.025511 | 3.61e-19 | -0.211702 | 0.29291 | 0.47 | 81.28318385020347 |
| Ferritin | rs55789050 | GLP2R | T | A | -0.027 | 0.003571 | 6.07e-14 | 0.034541 | 0.0222813 | 0.121 | 57.16731933343063 |
| Ferritin | rs1542752 | OTOP3 | T | C | 0.034 | 0.004847 | 1.44e-12 | -0.0207968 | 0.0322338 | 0.519 | 49.205289875130525 |
| Ferritin | rs708686 | FUT6 | T | C | -0.031 | 0.004082 | 1.96e-14 | -0.0164453 | 0.0220977 | 0.457 | 57.67364327705364 |
| Ferritin | rs4808802 | ELL | C | G | 0.028 | 0.004337 | 3.42e-11 | -0.0153075 | 0.0254602 | 0.548 | 41.680912518516514 |
| Ferritin | rs601338 | FUT2 | G | A | 0.028 | 0.003571 | 7.04e-16 | -0.033211 | 0.0215225 | 0.123 | 61.48035439973884 |
| Ferritin | rs143041401 | FTL | A | G | 0.11 | 0.013266 | 4.03e-14 | -0.0774729 | 0.167007 | 0.643 | 68.75517382683047 |
| Ferritin | rs6029148 | MAFB | A | G | 0.046 | 0.006378 | 5.56e-12 | -0.00743422 | 0.0560836 | 0.895 | 52.01715956612773 |
| Ferritin | rs12693541 | SLC40A1 | C | T | 0.079 | 0.005357 | 2.21e-48 | -0.0399599 | 0.0329403 | 0.225 | 217.4757763311993 |
| Ferritin | rs1799945 | HFE | G | C | 0.059 | 0.005102 | 1.51e-31 | 0.0126856 | 0.0332197 | 0.703 | 133.72823564321166 |
| Ferritin | rs1800562 | HFE | A | G | 0.13 | 0.007653 | 1.85e-84 | -0.0688694 | 0.0553463 | 0.213 | 288.55146124935715 |
| Ferritin | rs34523089 | MTMR4 | T | C | 0.069 | 0.004847 | 3.16e-48 | -0.0259301 | 0.0289162 | 0.37 | 202.6525822625401 |
| Ferritin | rs855791 | TMPRSS6 | A | G | -0.044 | 0.003316 | 6.14e-37 | 0.0116852 | 0.0219295 | 0.594 | 176.06632898793873 |
| TSAT | rs13007705 | ERFE | T | C | 0.033 | 0.004592 | 1.10e-12 | 0.0153003 | 0.0214991 | 0.477 | 51.64450521434035 |
| TSAT | rs9399136 | MYB | C | T | 0.067 | 0.005102 | 5.32e-39 | 0.0233937 | 0.0220731 | 0.289 | 172.4521832238947 |
| TSAT | rs57659670 | DUOX2 | C | T | -0.058 | 0.008419 | 5.73e-12 | -0.0715093 | 0.0414136 | 0.0842 | 47.46079056556235 |
| TSAT | rs2005682 | HAMP | T | A | -0.032 | 0.005102 | 6.25e-11 | -0.00235181 | 0.0246982 | 0.924 | 39.33861341529698 |
| TSAT | rs4854760 | RAB6B | G | A | -0.096 | 0.006123 | 9.95e-83 | 0.0286358 | 0.0229267 | 0.212 | 245.81815074173952 |
| TSAT | rs3817672 | TFRC | C | T | 0.026 | 0.004337 | 2.29e-08 | -0.00365379 | 0.0208401 | 0.861 | 35.939154161373935 |
| TSAT | rs1799945 | HFE | G | C | 0.21 | 0.007653 | 6.10e-229 | 0.0126856 | 0.0332197 | 0.703 | 752.9656474021685 |
| TSAT | rs1800562 | HFE | A | G | 0.45 | 0.012755 | 1.00e-300 | -0.0688694 | 0.0553463 | 0.213 | 1244.6983150933809 |
| TSAT | rs7385804 | TFR2 | C | A | -0.062 | 0.004592 | 2.87e-39 | -0.0310026 | 0.0209965 | 0.14 | 182.2970413626486 |
| TSAT | rs855791 | TMPRSS6 | A | G | -0.17 | 0.005102 | 1.00e-300 | 0.0116852 | 0.0219295 | 0.594 | 1110.2401637715654 |
| TIBC | rs6025 | F5 | T | C | -0.093 | 0.017602 | 1.76e-08 | -0.0986927 | 0.0763247 | 0.196 | 27.915271995062174 |
| TIBC | rs59950280 | HGFAC | A | G | 0.033 | 0.005102 | 5.87e-11 | -0.0317185 | 0.0242836 | 0.191 | 41.83569336841642 |
| TIBC | rs9399136 | MYB | C | T | -0.033 | 0.005357 | 2.65e-10 | 0.0233937 | 0.0220731 | 0.289 | 37.94762384628683 |
| TIBC | rs17580 | SERPINA1 | A | T | 0.076 | 0.011735 | 1.19e-10 | 0.0134531 | 0.108185 | 0.901 | 41.943145470861005 |
| TIBC | rs57659670 | DUOX2 | C | T | 0.077 | 0.008674 | 3.67e-19 | -0.0715093 | 0.0414136 | 0.0842 | 78.80297523032027 |
| TIBC | rs112727702 | PRRG2 | T | G | 0.043 | 0.005612 | 2.08e-14 | -0.032538 | 0.0253306 | 0.199 | 58.70858139746363 |
| TIBC | rs1132274 | RRBP1 | A | C | 0.036 | 0.006378 | 1.93e-08 | 0.0281548 | 0.0303441 | 0.353 | 31.85928109532208 |
| TIBC | rs12693541 | SLC40A1 | C | T | -0.048 | 0.007398 | 2.53e-11 | -0.0399599 | 0.0329403 | 0.225 | 42.09725913954518 |
| TIBC | rs4854760 | RAB6B | G | A | 0.34 | 0.007653 | 1.00e-300 | 0.0286358 | 0.0229267 | 0.212 | 1973.760291149449 |
| TIBC | rs3817672 | TFRC | C | T | -0.031 | 0.004592 | 6.32e-11 | -0.00365379 | 0.0208401 | 0.861 | 45.57426034066215 |
| TIBC | rs1799945 | HFE | G | C | -0.12 | 0.007653 | 4.29e-66 | 0.0126856 | 0.0332197 | 0.703 | 245.86633384560605 |
| TIBC | rs1800562 | HFE | A | G | -0.45 | 0.010204 | 1.00e-300 | -0.0688694 | 0.0553463 | 0.213 | 1944.841117333408 |
| TIBC | rs1495743 | NAT2 | G | C | -0.043 | 0.005867 | 9.00e-14 | 0.0210094 | 0.0239793 | 0.381 | 53.71613229089369 |
| TIBC | rs174546 | FADS1 | T | C | 0.046 | 0.004847 | 6.62e-22 | 0.0380243 | 0.0211856 | 0.0727 | 90.06781433890673 |
| TIBC | rs855791 | TMPRSS6 | A | G | 0.026 | 0.004592 | 2.88e-08 | 0.0116852 | 0.0219295 | 0.594 | 32.05848073911302 |

*Exposure: independent variant effects (SD units, minor allele coded as effect allele) from Bell et al. 2021 (GWAS Catalog GCST011366–GCST011369; all P < 3 × 10⁻⁸, pairwise r² < 0.1). Outcome: FinnGen R11 DM_NEPHROPATHY, harmonised to the exposure effect allele; palindromic variants oriented by allele frequency (discarded if 0.42–0.58). All instruments exceed F = 10 (minimum 27.9). Per-exposure IVW, weighted-median and MR-Egger estimates are reported in main-text Table 6.*

**Supplementary Table S10. Two-sample MR of serum urate vs FinnGen R11 diabetic nephropathy (per-instrument harmonised statistics)**

| **rsID** | **Effect allele** | **Other allele** | **Exposure EAF** | **Exposure beta** | **Exposure SE** | **Exposure P** | **Outcome beta (log OR)** | **Outcome SE** | **Outcome P** | **F statistic** |
| --- | --- | --- | --- | --- | --- | --- | --- | --- | --- | --- |
| rs759027 | A | T | 0.6702 | -0.1492 | 0.0028 | 0.00e+00 | 0.0261233 | 0.0222336 | 0.24 | 2839.3673469387754 |
| rs2728125 | G | A | 0.0998999999999999 | 0.1795 | 0.0044 | 0.00e+00 | 0.0494213 | 0.043258 | 0.253 | 1664.2691115702476 |
| rs7678287 | G | A | 0.7916 | 0.3769 | 0.0034 | 0.00e+00 | 0.0107212 | 0.0266226 | 0.687 | 12288.37456747405 |
| rs1165209 | A | G | 0.5539 | 0.0907 | 0.0027 | 7.72e-246 | 0.040153 | 0.0215746 | 0.0627 | 1128.4622770919068 |
| rs17372915 | A | G | 0.5343 | -0.0751 | 0.0027 | 3.35e-169 | -0.000608843 | 0.0210728 | 0.977 | 773.6639231824416 |
| rs1171617 | T | G | 0.768 | 0.078 | 0.0033 | 2.94e-127 | -0.00210868 | 0.0285635 | 0.941 | 558.6776859504132 |
| rs1260326 | C | T | 0.6053 | -0.0673 | 0.0028 | 3.79e-126 | 0.00115655 | 0.0220774 | 0.958 | 577.7155612244898 |
| rs12313306 | T | C | 0.2449 | -0.0687 | 0.0031 | 5.57e-106 | -0.0293441 | 0.0244856 | 0.231 | 491.1227887617065 |
| rs10910845 | G | T | 0.5347 | -0.0552 | 0.0027 | 2.54e-92 | 0.0177373 | 0.0211481 | 0.402 | 417.9753086419752 |
| rs4971100 | A | G | 0.4245 | -0.0487 | 0.0027 | 2.81e-72 | 0.00661064 | 0.02091 | 0.752 | 325.3347050754457 |
| rs2581817 | C | G | 0.4221 | 0.0472 | 0.0027 | 5.24e-68 | 0.017146 | 0.0215305 | 0.426 | 305.60219478738 |
| rs12908437 | C | T | 0.631 | -0.0453 | 0.0028 | 3.45e-58 | 0.0353002 | 0.0217349 | 0.104 | 261.7461734693877 |
| rs2941484 | T | C | 0.4452 | 0.0423 | 0.0027 | 5.58e-55 | 0.0025688 | 0.0208875 | 0.902 | 245.4444444444444 |
| rs10223666 | C | G | 0.6983 | 0.0455 | 0.0029 | 1.49e-54 | -0.0545301 | 0.0222271 | 0.0142 | 246.1652794292509 |
| rs11072567 | G | A | 0.51 | 0.0405 | 0.0027 | 1.50e-50 | -0.0101856 | 0.0211229 | 0.63 | 225.0 |
| rs17632159 | C | G | 0.3051 | -0.0441 | 0.003 | 7.06e-48 | 0.0282992 | 0.0241238 | 0.241 | 216.09 |
| rs35368205 | T | C | 0.1956 | -0.0478 | 0.0034 | 5.81e-46 | -0.0173364 | 0.027348 | 0.526 | 197.65051903114195 |
| rs653178 | T | C | 0.5212 | -0.0374 | 0.0027 | 2.28e-43 | -0.043532 | 0.0210789 | 0.0389 | 191.8737997256516 |
| rs3794748 | G | A | 0.6012 | -0.0387 | 0.0028 | 5.99e-43 | -0.00724003 | 0.0213164 | 0.734 | 191.03188775510205 |
| rs10277115 | T | A | 0.7603 | 0.0427 | 0.0034 | 4.98e-37 | 0.0196094 | 0.0243887 | 0.421 | 157.72404844290662 |
| rs57652769 | T | C | 0.3114 | -0.0366 | 0.0029 | 6.45e-36 | 0.0155702 | 0.0226369 | 0.492 | 159.281807372176 |
| rs34861762 | T | C | 0.4164 | 0.0337 | 0.0027 | 1.55e-35 | 0.0481142 | 0.0209512 | 0.0216 | 155.78737997256513 |
| rs963837 | C | T | 0.4502 | -0.0329 | 0.0027 | 5.99e-34 | 0.0144997 | 0.0211485 | 0.493 | 148.47873799725647 |
| rs4140872 | T | C | 0.7556 | -0.0375 | 0.0031 | 7.76e-33 | -0.014405 | 0.0232409 | 0.535 | 146.33194588969826 |
| rs62052820 | A | G | 0.222 | 0.0384 | 0.0033 | 3.30e-32 | 0.0238189 | 0.0251999 | 0.345 | 135.40495867768593 |
| rs114165349 | C | G | 0.0249 | 0.1066 | 0.0091 | 1.09e-31 | -0.0339321 | 0.0535109 | 0.526 | 137.22448979591834 |
| rs10265221 | C | T | 0.2865 | 0.0353 | 0.003 | 2.70e-31 | 0.0218568 | 0.0248063 | 0.378 | 138.45444444444442 |
| rs10405423 | A | C | 0.6617 | 0.034 | 0.0029 | 3.16e-31 | -0.0324074 | 0.0218065 | 0.137 | 137.45541022592155 |
| rs17050272 | A | G | 0.4149 | 0.0324 | 0.0028 | 1.29e-30 | -0.00495508 | 0.0209203 | 0.813 | 133.89795918367346 |
| rs11693363 | C | A | 0.1338 | -0.0419 | 0.004 | 1.43e-25 | -0.0268351 | 0.0320586 | 0.403 | 109.725625 |
| rs1047891 | A | C | 0.3137 | -0.0305 | 0.0029 | 1.88e-25 | -0.0167059 | 0.0224139 | 0.456 | 110.61236623067778 |
| rs9895661 | T | C | 0.8254 | 0.0378 | 0.0037 | 1.05e-24 | 0.0158294 | 0.0267712 | 0.554 | 104.37107377647918 |
| rs187355703 | G | C | 0.0252 | 0.0891 | 0.0089 | 1.14e-23 | -0.0677311 | 0.0691789 | 0.328 | 100.2248453478096 |
| rs3780495 | C | A | 0.3127999999999999 | -0.0289 | 0.0029 | 5.11e-23 | -0.00210738 | 0.0238137 | 0.929 | 99.31153388822833 |
| rs10754894 | A | G | 0.3104 | -0.0282 | 0.0029 | 5.41e-22 | -0.0156621 | 0.0219253 | 0.475 | 94.55885850178362 |
| rs34974633 | A | G | 0.4777 | -0.026 | 0.0027 | 8.07e-22 | -0.0438597 | 0.0212561 | 0.0391 | 92.72976680384085 |
| rs455213 | C | T | 0.4572 | 0.0256 | 0.0027 | 3.34e-21 | -0.0260562 | 0.0213468 | 0.222 | 89.89849108367626 |
| rs3842763 | T | G | 0.2364 | -0.0308 | 0.0034 | 4.72e-20 | 0.00434342 | 0.0246276 | 0.86 | 82.06228373702425 |
| rs3751812 | T | G | 0.3961 | 0.0257 | 0.0028 | 7.28e-20 | 0.00107377 | 0.0210276 | 0.959 | 84.24617346938776 |
| rs538656 | T | G | 0.2372 | 0.0284 | 0.0031 | 1.58e-19 | 0.0249949 | 0.0264611 | 0.345 | 83.92924037460979 |
| rs4735337 | C | T | 0.5199 | 0.0244 | 0.0027 | 2.09e-19 | -0.0478707 | 0.0209736 | 0.0225 | 81.66803840877914 |
| rs7666785 | G | A | 0.5992 | -0.0243 | 0.0027 | 2.93e-19 | -0.00667097 | 0.0216289 | 0.758 | 80.99999999999997 |
| rs9420446 | T | C | 0.1453 | -0.0349 | 0.0039 | 3.62e-19 | -0.0287751 | 0.0272902 | 0.292 | 80.07955292570678 |
| rs219781 | T | G | 0.2562 | -0.0279 | 0.0031 | 6.70e-19 | 0.0242764 | 0.0253378 | 0.338 | 81.0 |
| rs10164318 | G | T | 0.6745 | -0.0258 | 0.0029 | 1.15e-18 | 0.0238648 | 0.0237031 | 0.314 | 79.14863258026162 |
| rs62262463 | G | A | 0.0957 | 0.042 | 0.0048 | 1.25e-18 | -0.0815457 | 0.0305985 | 0.0077 | 76.56250000000003 |
| rs7644383 | T | C | 0.7279 | 0.0266 | 0.003 | 1.81e-18 | 0.00512177 | 0.0239034 | 0.83 | 78.61777777777776 |
| rs1800961 | T | C | 0.0324 | -0.07 | 0.008 | 2.53e-18 | 0.00374561 | 0.0490715 | 0.939 | 76.5625 |
| rs73486469 | G | A | 0.145 | 0.034 | 0.0039 | 2.85e-18 | 0.0528446 | 0.0314924 | 0.0933 | 76.00262984878371 |
| rs738408 | T | C | 0.223 | -0.0288 | 0.0034 | 9.92e-18 | -0.00548891 | 0.0247594 | 0.825 | 71.75086505190312 |
| rs62294340 | A | G | 0.3752 | -0.024 | 0.0028 | 1.60e-17 | -0.00189563 | 0.0233823 | 0.935 | 73.46938775510203 |
| rs10782230 | A | G | 0.4845 | 0.0227 | 0.0027 | 5.26e-17 | 0.00637227 | 0.020926 | 0.761 | 70.68449931412896 |
| rs8321 | C | A | 0.1198 | 0.0354 | 0.0042 | 5.39e-17 | 0.178584 | 0.038559 | 3.63e-06 | 71.04081632653062 |
| rs1940804 | T | C | 0.6115 | -0.0232 | 0.0028 | 1.78e-16 | -0.0270341 | 0.0210995 | 0.2 | 68.65306122448978 |
| rs12044883 | A | G | 0.6334 | 0.0231 | 0.0028 | 2.40e-16 | 0.0164288 | 0.0219545 | 0.454 | 68.0625 |
| rs2466077 | T | G | 0.5408 | -0.0222 | 0.0027 | 2.48e-16 | 0.00178975 | 0.0211 | 0.932 | 67.60493827160492 |
| rs9572784 | T | C | 0.3801 | -0.0229 | 0.0028 | 4.32e-16 | 0.0256664 | 0.0213626 | 0.23 | 66.88903061224491 |
| rs1289000 | G | A | 0.5057 | 0.022 | 0.0027 | 4.58e-16 | 0.00574903 | 0.0211849 | 0.786 | 66.39231824417008 |
| rs40270 | C | A | 0.7691 | 0.0263 | 0.0033 | 5.89e-16 | -0.0137081 | 0.0230337 | 0.552 | 63.51606978879706 |
| rs193220 | T | C | 0.3158 | -0.0235 | 0.0029 | 9.48e-16 | 0.016003 | 0.0240366 | 0.506 | 65.66587395957194 |
| rs80120242 | T | A | 0.0541 | 0.0505 | 0.0064 | 2.79e-15 | 0.0121957 | 0.0438225 | 0.781 | 62.261962890625 |
| rs11718633 | T | C | 0.1992 | -0.0263 | 0.0034 | 4.86e-15 | -0.00476115 | 0.0264249 | 0.857 | 59.8347750865052 |
| rs10901812 | A | G | 0.2647 | 0.0237 | 0.003 | 5.61e-15 | -0.027074 | 0.0228213 | 0.235 | 62.40999999999999 |
| rs72683923 | C | T | 0.0204999999999999 | -0.0781 | 0.0102 | 1.74e-14 | -0.0400057 | 0.0989071 | 0.686 | 58.62754709727027 |
| rs11205746 | G | A | 0.4336 | -0.0206 | 0.0027 | 2.84e-14 | 0.0309856 | 0.0237638 | 0.192 | 58.21124828532236 |
| rs17663700 | T | C | 0.4075 | -0.0214 | 0.0028 | 3.03e-14 | -0.0063846 | 0.0209232 | 0.76 | 58.41326530612244 |
| rs1234396 | C | T | 0.5005 | 0.0205 | 0.0027 | 3.78e-14 | -0.00398343 | 0.0209413 | 0.849 | 57.647462277091904 |
| rs2236270 | T | G | 0.3831 | 0.0213 | 0.0028 | 3.99e-14 | -0.0338078 | 0.0212678 | 0.112 | 57.86862244897959 |
| rs45551835 | A | G | 0.0152 | 0.0856 | 0.0115 | 9.09e-14 | 0.192482 | 0.10068 | 0.0559 | 55.405368620037805 |
| rs116402366 | A | G | 0.0257 | 0.0668 | 0.009 | 1.10e-13 | -0.0128779 | 0.0644172 | 0.842 | 55.089382716049386 |
| rs181671 | T | C | 0.5377 | 0.0201 | 0.0027 | 1.16e-13 | 0.0172424 | 0.0209366 | 0.41 | 55.41975308641975 |
| rs4293393 | G | A | 0.1834 | -0.0255 | 0.0035 | 1.91e-13 | -0.0939754 | 0.0249347 | 0.000164 | 53.08163265306121 |
| rs62107261 | C | T | 0.0484 | -0.0491 | 0.0067 | 2.68e-13 | -0.0274691 | 0.0760686 | 0.718 | 53.70483403876141 |
| rs62585352 | C | G | 0.0482 | -0.0483 | 0.0066 | 2.71e-13 | 0.123787 | 0.0787048 | 0.116 | 53.55578512396694 |
| rs13003810 | G | A | 0.8789 | -0.0307 | 0.0042 | 3.71e-13 | -0.0496257 | 0.0317542 | 0.118 | 53.429138321995474 |
| rs56252442 | T | G | 0.2527 | 0.0228 | 0.0031 | 3.97e-13 | 0.00777972 | 0.0237346 | 0.743 | 54.093652445369415 |
| rs141990161 | C | T | 0.0110999999999999 | -0.1107 | 0.0155 | 8.99e-13 | -0.109809 | 0.094705 | 0.246 | 51.00724245577524 |
| rs4675812 | A | G | 0.5885 | -0.0193 | 0.0027 | 1.04e-12 | 0.0122624 | 0.021476 | 0.568 | 51.096021947873794 |
| rs1965132 | A | C | 0.4949 | 0.0192 | 0.0027 | 1.35e-12 | 0.0101388 | 0.0212131 | 0.633 | 50.56790123456789 |
| rs11764933 | A | G | 0.5419 | 0.0191 | 0.0027 | 1.77e-12 | -0.0136343 | 0.0208727 | 0.514 | 50.04252400548696 |
| rs12790943 | T | C | 0.4244 | -0.0188 | 0.0027 | 3.90e-12 | 0.034856 | 0.0215075 | 0.105 | 48.48285322359396 |
| rs1049137 | G | A | 0.2533999999999999 | 0.0217 | 0.0031 | 4.97e-12 | 0.0134037 | 0.0242151 | 0.58 | 49.0 |
| rs1229984 | C | T | 0.9601 | -0.0625 | 0.0091 | 6.54e-12 | -0.276211 | 0.158955 | 0.0823 | 47.17123535804854 |
| rs6897575 | T | C | 0.564 | 0.0185 | 0.0027 | 8.49e-12 | -0.0205638 | 0.0213119 | 0.335 | 46.94787379972564 |
| rs7154553 | G | A | 0.2038999999999999 | 0.0228 | 0.0034 | 1.13e-11 | -0.0158169 | 0.0251515 | 0.529 | 44.96885813148791 |
| rs2788146 | C | T | 0.0363 | 0.049 | 0.0073 | 1.48e-11 | 0.0423188 | 0.0552811 | 0.444 | 45.05535747795084 |
| rs700750 | A | C | 0.6269 | 0.019 | 0.0028 | 1.53e-11 | 0.00750764 | 0.0227427 | 0.741 | 46.045918367346935 |
| rs10075612 | T | G | 0.2772 | 0.0204 | 0.003 | 1.76e-11 | 0.0506468 | 0.0236297 | 0.0321 | 46.24000000000001 |
| rs7309423 | C | T | 0.2178999999999999 | 0.0218 | 0.0033 | 1.99e-11 | -0.00444363 | 0.0285002 | 0.876 | 43.64003673094582 |
| rs8111514 | A | G | 0.3402 | -0.0196 | 0.0029 | 2.08e-11 | 0.0366943 | 0.0224566 | 0.102 | 45.67895362663496 |
| rs2235811 | G | A | 0.4809 | -0.0181 | 0.0027 | 2.35e-11 | -0.0382995 | 0.0209413 | 0.0674 | 44.93964334705076 |
| rs2511722 | T | C | 0.8603 | -0.0259 | 0.0039 | 3.13e-11 | -0.00944973 | 0.0375236 | 0.801 | 44.103221564760034 |
| rs7214410 | G | A | 0.5524 | 0.0177 | 0.0027 | 6.37e-11 | -0.0236733 | 0.0208698 | 0.257 | 42.9753086419753 |
| rs56240036 | T | C | 0.33 | -0.0191 | 0.0029 | 6.61e-11 | -0.00167588 | 0.0224707 | 0.941 | 43.3781212841855 |
| rs1360485 | T | C | 0.7002 | 0.0198 | 0.003 | 6.72e-11 | 0.00206726 | 0.0219731 | 0.925 | 43.56000000000001 |
| rs2193172 | C | G | 0.1991 | -0.0219 | 0.0034 | 7.01e-11 | -0.0697423 | 0.0279179 | 0.0125 | 41.48875432525952 |
| rs17217119 | G | A | 0.2017 | -0.0218 | 0.0034 | 8.54e-11 | -0.0153515 | 0.0245941 | 0.532 | 41.11072664359862 |
| rs2197170 | G | A | 0.4862999999999999 | 0.0175 | 0.0027 | 1.04e-10 | 0.00894312 | 0.0208524 | 0.668 | 42.00960219478738 |
| rs10995554 | G | A | 0.3438 | 0.018 | 0.0028 | 1.66e-10 | 0.0268076 | 0.0219452 | 0.222 | 41.32653061224489 |
| rs1800977 | A | G | 0.332 | -0.0186 | 0.0029 | 2.04e-10 | 0.0135266 | 0.0210552 | 0.521 | 41.13674197384066 |
| rs148190310 | A | G | 0.0261 | 0.0585 | 0.0092 | 2.12e-10 | 0.037509 | 0.0828078 | 0.651 | 40.43301039697543 |
| rs1956442 | G | A | 0.7037 | -0.0185 | 0.0029 | 2.55e-10 | -0.00897661 | 0.0237874 | 0.706 | 40.69560047562426 |
| rs4843059 | G | A | 0.3728 | 0.0178 | 0.0028 | 2.63e-10 | 0.0128009 | 0.0219344 | 0.559 | 40.41326530612245 |
| rs10163551 | T | C | 0.3038 | 0.0182 | 0.0029 | 4.92e-10 | 0.0137435 | 0.0236801 | 0.562 | 39.38644470868015 |
| rs57158761 | G | A | 0.4347999999999999 | 0.0175 | 0.0028 | 5.22e-10 | -0.00494214 | 0.0214046 | 0.817 | 39.062500000000014 |
| rs1521324 | T | G | 0.1462 | -0.0235 | 0.0038 | 5.75e-10 | 0.0162363 | 0.02666 | 0.543 | 38.24445983379501 |
| rs4082052 | C | T | 0.3460999999999999 | 0.0174 | 0.0028 | 6.54e-10 | 0.0233623 | 0.0223063 | 0.295 | 38.6173469387755 |
| rs4468717 | T | C | 0.0793 | -0.0338 | 0.0055 | 9.53e-10 | 0.0296358 | 0.0306528 | 0.334 | 37.76661157024793 |
| rs61595505 | T | C | 0.0971 | 0.0277 | 0.0046 | 1.15e-09 | 0.0327188 | 0.0358105 | 0.361 | 36.26134215500944 |
| rs56283750 | T | C | 0.6548 | 0.0178 | 0.0029 | 1.17e-09 | -0.0172538 | 0.0210403 | 0.412 | 37.67419738406659 |
| rs2823139 | A | G | 0.3386 | 0.0178 | 0.0029 | 1.17e-09 | 0.0316143 | 0.0216364 | 0.144 | 37.67419738406659 |
| rs6492910 | A | G | 0.7489 | -0.0191 | 0.0031 | 1.21e-09 | -0.00804635 | 0.0223105 | 0.718 | 37.96149843912591 |
| rs1963279 | A | T | 0.9193 | 0.0329 | 0.0054 | 1.25e-09 | 0.000218859 | 0.0368595 | 0.995 | 37.11968449931412 |
| rs2903386 | C | T | 0.3767 | 0.0164 | 0.0027 | 1.41e-09 | 0.00887223 | 0.0221615 | 0.689 | 36.89437585733882 |
| rs73349296 | T | G | 0.3054 | -0.0183 | 0.003 | 1.62e-09 | 0.00287505 | 0.0231393 | 0.901 | 37.21 |
| rs6115241 | G | C | 0.2269999999999999 | 0.0196 | 0.0033 | 1.64e-09 | -0.0426345 | 0.0248165 | 0.0858 | 35.276400367309456 |
| rs1051453 | T | C | 0.4069 | -0.0163 | 0.0027 | 1.77e-09 | -0.0276449 | 0.0210707 | 0.19 | 36.44581618655692 |
| rs11109717 | C | T | 0.3007999999999999 | -0.0176 | 0.0029 | 1.78e-09 | -0.00326362 | 0.0227064 | 0.886 | 36.83234244946493 |
| rs12543287 | C | G | 0.3703 | -0.0182 | 0.003 | 1.98e-09 | 0.0172053 | 0.0219418 | 0.433 | 36.80444444444444 |
| rs8071709 | C | A | 0.3938 | -0.0168 | 0.0028 | 2.46e-09 | -0.00144766 | 0.0235346 | 0.951 | 36.0 |
| rs17152558 | A | G | 0.2617 | 0.0186 | 0.0031 | 3.22e-09 | -0.00271362 | 0.0231955 | 0.907 | 36.0 |
| rs1899951 | T | C | 0.1256 | -0.0243 | 0.0041 | 3.59e-09 | 0.00516196 | 0.0283603 | 0.856 | 35.12730517549077 |
| rs4731549 | T | C | 0.5498 | -0.0158 | 0.0027 | 5.44e-09 | 0.0337386 | 0.0208737 | 0.106 | 34.24417009602195 |
| rs2972144 | G | A | 0.6416 | 0.0164 | 0.0028 | 5.82e-09 | 0.0580723 | 0.0218874 | 0.00797 | 34.3061224489796 |
| rs12720491 | A | G | 0.0333 | -0.046 | 0.0079 | 6.03e-09 | 0.0223178 | 0.0600527 | 0.71 | 33.90482294504085 |
| rs11158598 | G | A | 0.6287 | -0.0163 | 0.0028 | 7.19e-09 | -0.00542897 | 0.0211307 | 0.797 | 33.889030612244895 |
| rs1401635 | G | C | 0.6839 | -0.0169 | 0.0029 | 7.59e-09 | -0.0249052 | 0.0220611 | 0.259 | 33.96076099881094 |
| rs17807204 | G | A | 0.0727999999999999 | 0.03 | 0.0052 | 7.99e-09 | -0.0432515 | 0.0333449 | 0.195 | 33.28402366863905 |
| rs3769598 | G | A | 0.1409 | -0.0224 | 0.0039 | 9.30e-09 | 0.0210078 | 0.0312445 | 0.501 | 32.9888231426693 |
| rs316008 | T | G | 0.7601 | -0.018 | 0.0031 | 1.01e-08 | 0.000925079 | 0.0270498 | 0.973 | 33.714880332986475 |
| rs4149083 | T | A | 0.1629 | -0.0211 | 0.0037 | 1.02e-08 | -0.0413455 | 0.0255501 | 0.106 | 32.52081811541271 |
| rs684818 | T | C | 0.5247 | -0.0154 | 0.0027 | 1.30e-08 | 0.0475739 | 0.021113 | 0.0242 | 32.53223593964334 |
| rs429358 | C | T | 0.1542 | -0.0215 | 0.0038 | 1.43e-08 | -0.0635173 | 0.0277944 | 0.0223 | 32.01177285318558 |
| rs186905001 | C | A | 0.0063999999999999 | -0.1061 | 0.0187 | 1.51e-08 | 0.0511426 | 0.131575 | 0.698 | 32.19197003059853 |
| rs7093087 | A | G | 0.176 | 0.0202 | 0.0036 | 1.61e-08 | -0.0253724 | 0.0296138 | 0.392 | 31.484567901234563 |
| rs62308286 | G | T | 0.6231 | -0.0152 | 0.0027 | 2.00e-08 | 0.0349903 | 0.0210437 | 0.0964 | 31.692729766803843 |
| rs879620 | T | C | 0.6152 | 0.0158 | 0.0028 | 2.04e-08 | -0.00315067 | 0.0211687 | 0.882 | 31.84183673469388 |
| rs11205458 | G | C | 0.6647000000000001 | 0.0157 | 0.0028 | 2.50e-08 | 0.022437 | 0.0213999 | 0.294 | 31.44005102040816 |
| rs854917 | T | C | 0.737 | -0.0174 | 0.0031 | 3.06e-08 | -0.0150402 | 0.0241766 | 0.534 | 31.504682622268465 |
| rs62080003 | T | C | 0.5896 | -0.015 | 0.0027 | 3.06e-08 | 0.00984063 | 0.0209556 | 0.639 | 30.8641975308642 |
| rs420777 | G | A | 0.8495 | 0.0209 | 0.0038 | 3.56e-08 | -0.00618126 | 0.0291522 | 0.832 | 30.25 |
| rs6477754 | C | T | 0.1846999999999999 | -0.0197 | 0.0036 | 3.59e-08 | -0.047059 | 0.0341687 | 0.168 | 29.94521604938272 |
| rs1133400 | G | A | 0.2185 | 0.0185 | 0.0034 | 3.63e-08 | 0.0339238 | 0.0275974 | 0.219 | 29.606401384083046 |
| rs12708477 | C | A | 0.7691 | -0.0179 | 0.0033 | 3.65e-08 | 0.0298756 | 0.0241604 | 0.216 | 29.422405876951327 |
| rs553653 | T | G | 0.7401 | -0.0173 | 0.0031 | 3.67e-08 | 0.0173052 | 0.0253678 | 0.495 | 31.14360041623309 |
| rs58729412 | C | T | 0.282 | -0.0167 | 0.003 | 3.69e-08 | -0.0115839 | 0.0235616 | 0.623 | 30.987777777777776 |
| rs6661091 | C | A | 0.6595 | 0.0155 | 0.0028 | 3.75e-08 | 0.0389482 | 0.0220513 | 0.0774 | 30.644132653061224 |
| rs6651532 | C | T | 0.4902999999999999 | -0.0149 | 0.0027 | 3.78e-08 | -1.66921e-05 | 0.0209138 | 0.999 | 30.45404663923182 |
| rs76895963 | G | T | 0.0171 | -0.0684 | 0.0125 | 4.02e-08 | -0.0554866 | 0.0727821 | 0.446 | 29.942784 |

*Exposure: serum urate, Cho et al. 2024 cross-ancestry meta-analysis, European-ancestry arm (GCST90319906, n = 677,373; genome-wide-significant variants P < 5 × 10⁻⁸, pruned by 10-Mb distance clumping in the absence of a local LD reference panel). Outcome: FinnGen R11 DM_NEPHROPATHY, harmonised to the exposure effect allele; palindromic variants oriented by allele frequency (discarded if 0.42–0.58). All instruments exceed F = 10 (minimum 29.4). Summary estimates are reported in main-text Table 6.*

**Supplementary Table S11. Donor-level single-cell test in the KPMP/CELLxGENE human kidney snRNA-seq atlas (53 DKD vs 65 reference donors; podocytes detectable in 47 vs 62)**

| **Cell type** | **Gene** | **DKD donor median** | **Reference donor median** | **Wilcoxon P** | **n DKD donors** | **n reference donors** |
| --- | --- | --- | --- | --- | --- | --- |
| Podocyte | HMOX1 | 0.027 | 0.012 | 0.0479 | 47 | 62 |
| Podocyte | NFE2L2 | 0.829 | 0.771 | 0.4554 | 47 | 62 |
| Podocyte | ATF4 | 0.311 | 0.3 | 0.7021 | 47 | 62 |
| Podocyte | PER1 | 0.264 | 0.494 | < 0.0001 | 47 | 62 |
| Podocyte | IGFBP6 | 0.028 | 0.007 | 0.0906 | 47 | 62 |
| Podocyte | AMFR | 0.293 | 0.345 | 0.0907 | 47 | 62 |
| Podocyte | sig_score | 0.038 | -0.127 | 0.0006 | 47 | 62 |
| PT | HMOX1 | 0.163 | 0.132 | 0.0036 | 53 | 65 |
| PT | NFE2L2 | 0.647 | 0.666 | 0.7868 | 53 | 65 |
| PT | ATF4 | 0.183 | 0.197 | 0.2939 | 53 | 65 |
| PT | PER1 | 0.148 | 0.474 | < 0.0001 | 53 | 65 |
| PT | IGFBP6 | 0.03 | 0.011 | < 0.0001 | 53 | 65 |
| PT | AMFR | 0.29 | 0.34 | 0.0021 | 53 | 65 |
| PT | sig_score | 0.16 | -0.114 | < 0.0001 | 53 | 65 |

*Per-donor pseudobulk of log1p(CP10k)-normalised expression in the CZ CELLxGENE collection ‘Cellular and Spatial Drivers of Unresolved Injury and Functional Decline in the Human Kidney’ (Kidney Precision Medicine Project / HuBMAP atlas); groups defined by the ‘Conditions.Subtype’ field (biopsy-confirmed Diabetic Kidney Disease vs healthy reference tissue, including living-donor reference); proximal-tubule cells include all proximal-tubule segment labels. ‘sig_score’ is the direction-corrected signature score per donor (GSE30122 glomerular direction signs). Two-sided Wilcoxon rank-sum tests across donors (donor = unit of inference), the identical pipeline applied to the Wilson et al. 2022 dataset (Supplementary Table S7).*

**Supplementary Note S1. Protein-level evidence caveat for PER1**

Human Protein Atlas (HPA) normal-kidney data corroborated five of the six signature genes at the protein/RNA level (nTPM: HMOX1 288, ATF4 115, NFE2L2 102, AMFR 47, IGFBP6 11), with glomerular immunostaining confirmed for all five. PER1 showed only low renal transcript abundance (nTPM ≈ 8) and lacked kidney immunohistochemistry evidence in HPA; it is therefore omitted from all protein-level claims in the main text. This does not affect the transcriptomic-level findings, for which PER1 was significantly differentially expressed in both cohorts (GSE96804 glomeruli: log2FC −0.58, FDR = 1.0 × 10⁻⁴; GSE30122 glomeruli: log2FC −0.73, FDR = 1.6 × 10⁻⁴).

**Additional tables relocated from the main text to comply with journal display-item limits**

**Supplementary Table S12. Survey-weighted Cox models for all-cause mortality.**

| **Model** | **AL continuous, HR per point (95% CI)** | **P** | **AL ≥ 3 vs 0, HR (95% CI)** | **P** |
| --- | --- | --- | --- | --- |
| M1 crude | 1.08 (1.02–1.15) | 0.014 | 1.50 (1.14–1.96) | 0.003 |
| M2 + age, sex | 1.30 (1.22–1.40) | 9.5 × 10⁻¹⁵ | 2.55 (1.99–3.27) | 1.9 × 10⁻¹³ |
| M3 fully adjusted | 1.28 (1.18–1.38) | 3.1 × 10⁻⁹ | 2.41 (1.81–3.20) | 1.2 × 10⁻⁹ |

**Supplementary Table S13. Standardised association of biomarkers with the modified AL score (β per AL point).**

| **Mediator** | **n** | **β (95% CI)** | **P** |
| --- | --- | --- | --- |
| Ferritin (log) | 649 | +0.022 (−0.053 to +0.096) | 0.566 |
| Serum iron | 2,002 | −0.113 (−0.160 to −0.067) | 2.0 × 10⁻⁶ |
| GGT (log) | 2,003 | +0.180 (+0.132 to +0.227) | 1.2 × 10⁻¹³ |
| Uric acid | 2,003 | +0.153 (+0.102 to +0.203) | 2.8 × 10⁻⁹ |
| LDH (log) | 1,998 | +0.080 (+0.032 to +0.127) | 1.1 × 10⁻³ |

**Supplementary Table S14. Cross-cohort expression of the 6-gene signature (log₂FC with FDR).**

| **Gene** | **GSE96804 glomeruli** | **GSE30122 glomeruli** | **GSE30122 tubulointerstitium** |
| --- | --- | --- | --- |
| HMOX1 | −0.20 (0.218) | +1.43 (9.9 × 10⁻⁵) | −0.32 (0.475) |
| NFE2L2 | −0.02 (0.745) | −0.76 (2.8 × 10⁻⁴) | +0.87 (0.054) |
| ATF4 | −0.07 (0.409) | −0.36 (0.029) | +0.20 (0.310) |
| PER1 | −0.58 (1.0 × 10⁻⁴) | −0.73 (1.6 × 10⁻⁴) | −0.84 (3.6 × 10⁻⁴) |
| IGFBP6 | +1.13 (4.7 × 10⁻⁵) | +0.77 (3.2 × 10⁻⁴) | +0.78 (0.032) |
| AMFR | −0.15 (0.105) | +0.65 (0.125) | +0.42 (0.492) |

**Supplementary Table S15. cis-Mendelian randomisation of signature-gene expression against FinnGen R11 diabetic nephropathy (Wald ratios with delta-method SE).**

| **Gene** | **Tissue** | **Instrument** | **F** | **Permutation P** | **Wald β (SE)** | **P** | **FDR q** | **Passes filter** |
| --- | --- | --- | --- | --- | --- | --- | --- | --- |
| HMOX1 | Whole blood | rs929026 | 11.5 | 0.815 | −0.377 (0.211) | 0.074 | 0.486 | No |
| HMOX1 | Kidney cortex | rs9622164 | 10.0 | 0.974 | +0.112 (0.076) | 0.141 | 0.486 | No |
| NFE2L2 | Whole blood | rs2364728 | 14.2 | 0.288 | −0.174 (0.112) | 0.121 | 0.486 | No |
| NFE2L2 | Kidney cortex | rs1448523 | 21.1 | 0.024 | +0.023 (0.038) | 0.545 | 0.817 | Yes |
| ATF4 | Whole blood | rs10854721 | 24.0 | 0.009 | +0.057 (0.190) | 0.766 | 0.929 | Yes |
| ATF4 | Kidney cortex | rs5757734 | 12.8 | 0.252 | +0.063 (0.064) | 0.324 | 0.555 | No |
| PER1 | Whole blood | rs6503075 | 12.2 | 0.666 | −0.018 (0.206) | 0.929 | 0.929 | No |
| PER1 | Kidney cortex | rs4792203 | 11.2 | 0.864 | −0.061 (0.052) | 0.243 | 0.486 | No |
| IGFBP6 | Whole blood | rs112119401 | 13.0 | 0.495 | −0.016 (0.140) | 0.911 | 0.929 | No |
| IGFBP6 | Kidney cortex | rs35969387 | 8.0 | 0.960 | +0.019 (0.070) | 0.784 | 0.929 | No |
| AMFR | Whole blood | rs150414495 | 13.6 | 0.396 | +0.185 (0.149) | 0.215 | 0.486 | No |
| AMFR | Kidney cortex | rs150414495 | 11.9 | 0.557 | +0.091 (0.074) | 0.218 | 0.486 | No |

**Supplementary Table S16. Two-sample Mendelian randomisation of iron-homeostasis biomarkers (Bell et al. instruments) and serum urate (Cho et al. instruments) against FinnGen R11 diabetic nephropathy.**

| **Exposure** | **SNPs** | **Min F** | **IVW OR (95% CI)** | **P** | **Weighted-median OR (95% CI)** | **P** | **MR-Egger OR** | **P** | **Egger intercept P** | **Q P** | **Steiger** |
| --- | --- | --- | --- | --- | --- | --- | --- | --- | --- | --- | --- |
| Serum iron | 13 | 33 | 1.03 (0.86–1.24) | 0.743 | 0.93 (0.73–1.19) | 0.582 | 0.85 | 0.219 | 0.049 | 0.282 | OK |
| Ferritin | 36 | 31 | 0.90 (0.71–1.15) | 0.398 | 0.76 (0.53–1.11) | 0.155 | 0.92 | 0.737 | 0.912 | 0.195 | OK |
| TSAT | 10 | 36 | 0.97 (0.84–1.12) | 0.693 | 0.93 (0.77–1.12) | 0.471 | 0.86 | 0.136 | 0.104 | 0.335 | OK |
| TIBC | 15 | 28 | 1.08 (0.96–1.22) | 0.186 | 1.09 (0.95–1.24) | 0.215 | 1.12 | 0.146 | 0.485 | 0.260 | OK |
| Serum urate | 149 | 29 | 1.05 (0.95–1.17) | 0.320 | 1.03 (0.90–1.18) | 0.690 | 1.02 | 0.760 | 0.543 | 0.002 | OK |

**Supplementary figures relocated from the main text to comply with journal display-item limits**

**Supplementary Table S17. Sensitivity to metabolic-syndrome adjustment: survey-weighted Cox models for all-cause mortality in the 1,429 participants with complete metabolic-syndrome components (573 deaths).**

**Supplementary Table S18. Baseline characteristics of the CHARLS replication cohort by AL group (survey-weighted means (SD) or percentages; n = 1,155 AL < 3, n = 465 AL ≥ 3).** Died and lost to follow-up refer to the full 2011–2023 follow-up window.

| **Characteristic** | **AL < 3** | **AL ≥ 3** |
| --- | --- | --- |
| Age, years | 61.0 (9.5) | 60.2 (9.4) |
| Female, % | 55.2 | 50.9 |
| Education (1–3 scale) | 1.1 (0.4) | 1.1 (0.4) |
| Rural residence, % | 70.5 | 68.7 |
| Current smoker, % | 27.9 | 26.5 |
| Drinks alcohol, % | 29.7 | 32.6 |
| HbA1c, % | 6.0 (1.5) | 6.2 (1.6) |
| Baseline eGFR, mL/min/1.73 m² | 93.1 (15.8) | 92.7 (18.0) |
| BMI, kg/m² | 23.8 (4.0) | 27.7 (6.6) |
| Waist circumference, cm | 85.9 (12.5) | 94.1 (12.2) |
| Systolic BP, mmHg | 132.7 (29.8) | 151.9 (36.2) |
| Diastolic BP, mmHg | 74.6 (10.4) | 84.8 (11.4) |
| Total cholesterol, mg/dL | 191.6 (38.4) | 220.1 (51.3) |
| Triglycerides, mg/dL | 145.0 (102.8) | 325.4 (284.1) |
| HDL cholesterol, mg/dL | 48.5 (14.7) | 37.6 (14.3) |
| C-reactive protein, mg/L | 3.0 (8.0) | 5.4 (11.1) |
| Uric acid, mg/dL | 4.5 (1.3) | 5.1 (1.5) |
| AL score (0–7) | 1.0 (0.8) | 3.7 (0.9) |
| Metabolic syndrome, % | 62.0 | 95.3 |
| Died during follow-up, % | 20.6 | 20.8 |
| Lost to follow-up, % | 27.7 | 27.6 |

**Supplementary Table S19. All Cox models for all-cause mortality in CHARLS (blood-weighted with community clustering unless marked unweighted; AL ≥ 3 vs < 3 or per-point). All estimates were concordantly null. Model 1: age and sex; Model 2: plus education, rural residence, smoking and alcohol; Model 3: plus HbA1c and baseline eGFR.**

| **Analysis** | **N** | **Events** | **Weighted** | **HR (95% CI)** | **P** |
| --- | --- | --- | --- | --- | --- |
| Primary, Model 1, AL ≥3 vs <3 | 1620 | 321 | yes | 1.00 (0.75–1.32) | 0.979 |
| Primary, Model 1, AL per point | 1620 | 321 | yes | 1.05 (0.97–1.15) | 0.219 |
| Primary, Model 2, AL ≥3 vs <3 | 1611 | 314 | yes | 0.99 (0.74–1.32) | 0.943 |
| Primary, Model 2, AL per point | 1611 | 314 | yes | 1.06 (0.97–1.15) | 0.213 |
| Primary, Model 3, AL ≥3 vs <3 | 1594 | 311 | yes | 0.91 (0.67–1.24) | 0.534 |
| Primary, Model 3, AL per point | 1594 | 311 | yes | 1.03 (0.94–1.12) | 0.556 |
| Unweighted, Model 1, AL ≥3 vs <3 | 1620 | 321 | no | 1.02 (0.80–1.31) | 0.863 |
| Unweighted, Model 1, AL per point | 1620 | 321 | no | 1.06 (0.99–1.14) | 0.111 |
| Unweighted, Model 2, AL ≥3 vs <3 | 1611 | 314 | no | 1.02 (0.79–1.31) | 0.901 |
| Unweighted, Model 2, AL per point | 1611 | 314 | no | 1.07 (0.99–1.15) | 0.091 |
| Unweighted, Model 3, AL ≥3 vs <3 | 1594 | 311 | no | 0.92 (0.70–1.21) | 0.557 |
| Unweighted, Model 3, AL per point | 1594 | 311 | no | 1.03 (0.95–1.11) | 0.476 |
| MetS-adjusted, Model 3, AL ≥3 vs <3 | 1594 | 311 | yes | 0.98 (0.70–1.37) | 0.901 |
| MetS-adjusted, Model 3, AL per point | 1594 | 311 | yes | 1.07 (0.97–1.18) | 0.191 |
| Death-time lower bound, Model 3, AL ≥3 vs <3 | 1594 | 311 | yes | 0.93 (0.68–1.27) | 0.649 |
| Death-time upper bound, Model 3, AL ≥3 vs <3 | 1594 | 311 | yes | 0.94 (0.69–1.29) | 0.710 |
| Precise-date subset, Model 3, AL ≥3 vs <3 | 1321 | 38 | yes | 0.87 (0.37–2.07) | 0.756 |
| 2-year landmark, Model 3, AL ≥3 vs <3 | 1537 | 276 | yes | 0.89 (0.63–1.25) | 0.491 |
| 2-year landmark, Model 3, AL per point | 1537 | 276 | yes | 1.02 (0.93–1.13) | 0.643 |
| Lost-to-follow-up as event, Model 3, AL ≥3 vs <3 | 1594 | 758 | yes | 0.95 (0.79–1.15) | 0.621 |
| High-dose threshold, Model 3, AL ≥4 vs <4 | 1594 | 311 | yes | 1.02 (0.67–1.55) | 0.924 |
| High-dose threshold, Model 1, AL ≥4 vs <4 | 1620 | 321 | yes | 1.04 (0.69–1.57) | 0.858 |
| Men, Model 3, AL ≥3 vs <3 | 735 | 177 | yes | 1.27 (0.87–1.86) | 0.217 |
| Men, Model 3, AL per point | 735 | 177 | yes | 1.10 (0.98–1.23) | 0.090 |
| Women, Model 3, AL ≥3 vs <3 | 859 | 134 | yes | 0.61 (0.38–0.99) | 0.044 |
| Women, Model 3, AL per point | 859 | 134 | yes | 0.94 (0.81–1.09) | 0.395 |
| Excluding baseline eGFR <60, Model 3, AL ≥3 vs <3 | 1532 | 286 | yes | 0.86 (0.62–1.21) | 0.390 |
| Excluding baseline eGFR <60, Model 3, AL per point | 1532 | 286 | yes | 1.01 (0.92–1.11) | 0.780 |
| 6-component AL, Model 3, AL ≥3 vs <3 | 1594 | 311 | yes | 0.95 (0.69–1.29) | 0.723 |
| 6-component AL, Model 3, AL per point | 1594 | 311 | yes | 1.04 (0.94–1.14) | 0.443 |
| Uric-acid-substituted AL, Model 3, AL ≥3 vs <3 | 1594 | 311 | yes | 0.97 (0.73–1.28) | 0.827 |
| Uric-acid-substituted AL, Model 3, AL per point | 1594 | 311 | yes | 1.01 (0.93–1.10) | 0.800 |
| Waist-extended AL, Model 3, AL ≥3 vs <3 | 1591 | 310 | yes | 0.86 (0.65–1.15) | 0.320 |
| Waist-extended AL, Model 3, AL per point | 1591 | 310 | yes | 1.01 (0.93–1.09) | 0.826 |
| AL × sex interaction term, Model 3, AL ≥ 3 vs <3 | 1,594 | 311 | yes | 0.51 (0.28–0.91) | 0.022 |
| AL × sex interaction term, Model 3, AL per point | 1,594 | 311 | yes | 0.87 (0.73–1.05) | 0.151 |

**Supplementary Table S20. Four-year kidney outcomes in CHARLS (2011–2015; weighted logistic models for binary endpoints, weighted linear models for the annualised slope, all with community clustering; estimates are odds ratios for binary endpoints and mL/min/1.73 m²/year differences for the slope).**

| **Analysis** | **N** | **Events** | **Weighted** | **Estimate (95% CI)** | **P** |
| --- | --- | --- | --- | --- | --- |
| eGFR decline ≥30% — Model 1, AL ≥ 3 vs <3 | 920 | 42 | yes | 3.10 (1.41–6.80) | 0.005 |
| eGFR decline ≥30% — Model 1, AL per point | 920 | 42 | yes | 1.36 (1.04–1.78) | 0.024 |
| eGFR decline ≥30% — Model 2, AL ≥ 3 vs <3 | 918 | 42 | yes | 3.03 (1.39–6.61) | 0.005 |
| eGFR decline ≥30% — Model 2, AL per point | 918 | 42 | yes | 1.36 (1.04–1.77) | 0.025 |
| eGFR decline ≥30% — Model 3, AL ≥ 3 vs <3 | 913 | 42 | yes | 3.01 (1.37–6.59) | 0.006 |
| eGFR decline ≥30% — Model 3, AL per point | 913 | 42 | yes | 1.35 (1.05–1.74) | 0.018 |
| eGFR decline ≥40% — Model 1, AL ≥ 3 vs <3 | 920 | 30 | yes | 2.75 (1.08–6.94) | 0.033 |
| eGFR decline ≥40% — Model 1, AL per point | 920 | 30 | yes | 1.35 (0.95–1.92) | 0.089 |
| eGFR decline ≥40% — Model 2, AL ≥ 3 vs <3 | 918 | 30 | yes | 2.71 (1.09–6.76) | 0.033 |
| eGFR decline ≥40% — Model 2, AL per point | 918 | 30 | yes | 1.36 (0.96–1.93) | 0.083 |
| eGFR decline ≥40% — Model 3, AL ≥ 3 vs <3 | 913 | 30 | yes | 2.75 (1.11–6.82) | 0.029 |
| eGFR decline ≥40% — Model 3, AL per point | 913 | 30 | yes | 1.37 (0.98–1.91) | 0.061 |
| Incident eGFR <60 — Model 1, AL ≥ 3 vs <3 | 895 | 41 | yes | 2.25 (1.00–5.07) | 0.050 |
| Incident eGFR <60 — Model 1, AL per point | 895 | 41 | yes | 1.27 (0.95–1.71) | 0.109 |
| Incident eGFR <60 — Model 2, AL ≥ 3 vs <3 | 893 | 41 | yes | 2.19 (0.98–4.88) | 0.056 |
| Incident eGFR <60 — Model 2, AL per point | 893 | 41 | yes | 1.27 (0.94–1.70) | 0.114 |
| Incident eGFR <60 — Model 3, AL ≥ 3 vs <3 | 889 | 41 | yes | 2.34 (1.04–5.25) | 0.040 |
| Incident eGFR <60 — Model 3, AL per point | 889 | 41 | yes | 1.29 (0.95–1.74) | 0.101 |
| Annualised eGFR slope — Model 1, AL ≥ 3 vs <3 | 920 |  | yes | -0.89 (-1.71–-0.08) | 0.032 |
| Annualised eGFR slope — Model 1, AL per point | 920 |  | yes | -0.15 (-0.41–0.10) | 0.246 |
| Annualised eGFR slope — Model 2, AL ≥ 3 vs <3 | 918 |  | yes | -0.90 (-1.70–-0.09) | 0.029 |
| Annualised eGFR slope — Model 2, AL per point | 918 |  | yes | -0.17 (-0.43–0.08) | 0.181 |
| Annualised eGFR slope — Model 3, AL ≥ 3 vs <3 | 913 |  | yes | -0.83 (-1.49–-0.18) | 0.013 |
| Annualised eGFR slope — Model 3, AL per point | 913 |  | yes | -0.23 (-0.44–-0.02) | 0.030 |
| eGFR decline ≥30% — unweighted, Model 3, AL ≥ 3 vs <3 | 913 | 42 | no | 2.49 (1.28–4.83) | 0.007 |
| eGFR decline ≥30% — 6-component AL, Model 3, continuous | 913 | 42 | yes | 1.41 (1.08–1.85) | 0.012 |
| eGFR decline ≥30% — uric-acid-substituted AL, Model 3, continuous | 913 | 42 | yes | 1.40 (1.10–1.78) | 0.007 |
| eGFR decline ≥30% — waist-extended AL, Model 3, continuous | 912 | 42 | yes | 1.27 (1.01–1.59) | 0.041 |
| eGFR decline ≥30% — Model 3, AL ≥ 4 vs <4 | 913 | 42 | yes | 2.90 (1.12–7.51) | 0.028 |
| eGFR decline ≥30% — MetS-adjusted, Model 3, AL ≥ 3 vs <3 | 913 | 42 | yes | 3.49 (1.53–7.95) | 0.003 |
| eGFR decline ≥40% — MetS-adjusted, Model 3, AL ≥ 3 vs <3 | 913 | 30 | yes | 2.80 (1.11–7.07) | 0.030 |
| Incident eGFR <60 — MetS-adjusted, Model 3, AL ≥ 3 vs <3 | 889 | 41 | yes | 2.60 (1.12–6.04) | 0.026 |
| Annualised eGFR slope — MetS-adjusted, Model 3, AL ≥ 3 vs <3 | 913 |  | yes | −0.92 (−1.64 to −0.20) | 0.012 |

**Supplementary Table S21. Exploratory uric-acid mediation of the AL–eGFR-slope association in CHARLS (n = 913; blood-weighted linear models with community clustering, Model 3 covariates). a-path: AL (per point) → serum uric acid (mg/dL); b-path: uric acid → annualised eGFR slope adjusted for AL; direct effect: AL → slope adjusted for uric acid. The product-of-coefficients indirect effect was −0.10 mL/min/1.73 m²/year (descriptive).**

| **Path** | **β (95% CI)** | **P** | **Interpretation** |
| --- | --- | --- | --- |
| a: AL per point → uric acid | 0.21 (0.12 to 0.30) | <0.001 | Higher AL tracks higher uric acid |
| b: uric acid → eGFR slope (AL-adjusted) | −0.48 (−0.75 to −0.22) | <0.001 | Higher uric acid tracks steeper decline |
| direct: AL per point → eGFR slope (urate-adjusted) | −0.13 (−0.33 to 0.07) | 0.197 | Attenuated; consistent with partial mediation |

| **Model** | **Term** | **HR (95% CI)** | **P** |
| --- | --- | --- | --- |
| M3 (AL groups only) | AL 1 vs 0 | 1.62 (1.17–2.23) | 0.0036 |
|  | AL 2 vs 0 | 1.45 (1.04–2.00) | 0.027 |
|  | AL ≥ 3 vs 0 | 2.47 (1.84–3.31) | 1.4 × 10⁻⁹ |
| M3 + MetS (binary) | AL 1 vs 0 | 1.66 (1.20–2.31) | 0.0024 |
|  | AL 2 vs 0 | 1.50 (1.08–2.09) | 0.015 |
|  | AL ≥ 3 vs 0 | 2.62 (1.92–3.59) | 1.7 × 10⁻⁹ |
|  | MetS | 0.85 (0.68–1.07) | 0.166 |
| M3 + MetS (0–4 count) | AL 1 vs 0 | 1.67 (1.19–2.35) | 0.0031 |
|  | AL 2 vs 0 | 1.52 (1.08–2.12) | 0.015 |
|  | AL ≥ 3 vs 0 | 2.66 (1.93–3.69) | 3.3 × 10⁻⁹ |
|  | MetS per component | 0.93 (0.85–1.02) | 0.129 |

**Supplementary Table S22. Component-level associations of the seven allostatic-load components with 4-year eGFR decline ≥ 30% in CHARLS (mutually adjusted weighted logistic model, n = 913, 42 events; Model 3 covariates, blood-sample weights, community-clustered variance). Components are sex-specific extreme-quartile flags; BH q: Benjamini–Hochberg-adjusted P across the seven tests.**

| **Component** | **Prevalence, %** | **OR (95% CI)** | **P** | **BH q** |
| --- | --- | --- | --- | --- |
| SBP high | 23.0 | 0.83 (0.31–2.2) | 0.7005 | 0.78 |
| DBP high | 24.0 | 1.27 (0.39–4.1) | 0.6915 | 0.78 |
| Total cholesterol high | 25.3 | 1.41 (0.66–2.99) | 0.3733 | 0.78 |
| Triglycerides high | 27.2 | 2.65 (1.18–5.98) | 0.0188 | 0.1316 |
| BMI high | 26.5 | 1.56 (0.74–3.28) | 0.2439 | 0.78 |
| CRP high | 22.5 | 1.36 (0.57–3.25) | 0.4939 | 0.78 |
| HDL-C low | 25.3 | 0.89 (0.38–2.07) | 0.78 | 0.78 |

**Supplementary Table S23. Adjusted 4-year absolute risks of the longitudinal kidney endpoints by AL ≥ 3 versus AL < 3 in CHARLS (g-computation on the weighted logistic Model 3 with blood-sample weights; 95% CIs from 1,000 community-cluster bootstrap replicates). RD: adjusted risk difference in percentage points; NNS: number needed to screen (1/RD).**

| **Endpoint** | **n (events)** | **Adjusted risk, AL ≥ 3, % (95% CI)** | **Adjusted risk, AL < 3, % (95% CI)** | **RD, pp (95% CI)** | **NNS** |
| --- | --- | --- | --- | --- | --- |
| eGFR decline ≥ 30% | 913 (42) | 10.09 (5.39–15.21) | 3.68 (1.65–6.21) | 6.42 (1.37–11.47) | 16 |
| eGFR decline ≥ 40% | 913 (30) | 7.19 (2.75–12.08) | 2.75 (1.07–5.13) | 4.43 (0.00–9.28) | 23 |
| Incident eGFR < 60 mL/min/1.73 m² | 889 (41) | 9.35 (4.30–14.25) | 4.35 (2.38–7.45) | 5.00 (-0.70–9.62) | 20 |

MetS defined per ATP III; in this all-diabetes cohort the glucose criterion is universally met, so MetS was defined as ≥ 2 of the 4 remaining criteria (waist circumference ≥ 102/88 cm in men/women; triglycerides ≥ 150 mg/dL; HDL cholesterol < 40/50 mg/dL in men/women; blood pressure ≥ 130/85 mmHg, measured values only – antihypertensive medication data unavailable). Models use the M3 covariate set (age, sex, education, poverty–income ratio, smoking, alcohol use, HbA1c, eGFR) with fasting-subsample survey weights. AL ≥ 3 × MetS interaction P = 0.45. Survey-weighted MetS prevalence was 72.4%; 91.9% of participants with AL ≥ 3 met MetS criteria vs 65.4% of those with AL < 3.

**Supplementary Figure S1.** Bootstrap stability of consensus feature selection: per-gene selection frequencies in GSE96804 vs GSE30122 glomeruli (1,000 bootstraps each). Signature genes are re-selected in 27.7–92.8% of GSE30122 resamples but ≤ 14.2% of GSE96804 resamples; no gene exceeds 50% in both cohorts.

Provided as separate file: Supplementary_Fig_S1_stability.png

**Supplementary Figure S2.** Donor-level replication attempt of the six-gene signature in Wilson et al. 2022 kidney-cortex snRNA-seq. Per-donor expression (dots) and medians (bars) for the six genes and the direction-corrected signature score in (A) podocytes and (B) proximal-tubule cells; no significant group differences (signature-score Wilcoxon P = 0.79 and 0.43).

Provided as separate file: Supplementary_Fig_S2_wilson2022_donor.png

**Supplementary Figure S3.** Pool-matched null control for the 60-gene stress × ferroptosis set. Distributions of (A) in-cohort out-of-fold AUC, (B) reverse-direction transfer AUC (train GSE30122 → test GSE96804) and (C) forward-direction transfer AUC (refit GSE96804 → test GSE30122) across 200 random 60-gene sets drawn from the GO-stress ∪ FerrDb union (n = 1,041 background genes), each processed by the identical three-algorithm consensus pipeline; red lines mark the real 60-gene set (OOF 1.000, reverse 0.684, forward 0.829; empirical P = 0.99, 0.43 and 0.38).

Provided as separate file: Supplementary_Fig_S3_null_control.png

**Supplementary Figure S4.** Donor-level replication of the six-gene signature in the KPMP/CELLxGENE biopsy-confirmed DKD snRNA-seq atlas (53 DKD vs 65 reference donors). Per-donor expression (dots) and medians (bars) for the six genes and the direction-corrected signature score in (A) podocytes (47 vs 62 donors with detected cells) and (B) proximal-tubule cells (53 vs 65); the signature score is significantly higher in DKD donors in both cell types (Wilcoxon P = 0.0006 and P < 0.0001).

Provided as separate file: Supplementary_Fig_S4_kpmp_donor.png

**Supplementary Figure S5. Study design and data sources.** Four-layer integrative design: (A) epidemiological layer (NHANES 1999–2010 with mortality linkage); (B) transcriptomic/machine-learning layer (GSE96804, GSE30122, GSE104948, GSE30528); (C) single-cell localisation (CZ CELLxGENE; Wilson et al. kidney cortex; KPMP/HuBMAP atlas); (D) genetic and pharmacological translation (cis-MR, genome-wide and two-sample MR, LINCS repositioning, Human Protein Atlas).

*Provided as separate file: Supplementary_Fig_S5_study_design.png*

**Supplementary Figure S6. Differential expression across three glomerular cohorts.** Volcano plots of glomerular differential expression in GSE96804 (41 DKD vs 20 controls) with cross-cohort directionality for GSE30122 glomeruli and tubulointerstitium; canonical ferroptosis genes annotated.

*Provided as separate file: Supplementary_Fig_S6_volcano_three_cohorts.png*

**Supplementary Figure S7. Single-cell localisation of the 6-gene signature.** Signature-gene expression across 15 kidney cell types (CZ CELLxGENE Census) in normal, type 2 diabetes and CKD kidneys, summarised as mean expression and fraction of expressing cells.

*Provided as separate file: Supplementary_Fig_S7_singlecell_localisation.png*

**Supplementary Figure S8. Mendelian randomisation results.** (A) cis-MR Wald ratios for signature-gene expression against FinnGen R11 diabetic nephropathy with delta-method standard errors and instrument-filtering status. (B) Two-sample MR of iron-homeostasis biomarkers and serum urate against diabetic nephropathy (IVW, weighted-median and MR-Egger estimates).

*Provided as separate file: Supplementary_Fig_S8_Mendelian_randomisation.png*

**Supplementary Figure S9. LINCS L1000 drug repositioning.** Candidate perturbagens reversing the DKD glomerular signature (33,132 conditions, Fisher enrichment, FDR < 0.05): reversal of the down-signature by the CDK inhibitors dinaciclib (two conditions) and CGP-60474 (CDK1/2), and (+)-JQ1 (BET inhibition), and by Torin-1 (mTOR inhibition); reversal of the up-signature by radicicol (HSP90 inhibition) and KIN001-043.

*Provided as separate file: Supplementary_Fig_S9_LINCS_repositioning.png*

**Supplementary Figure S10. Human Protein Atlas protein corroboration.** Normal-kidney immunohistochemistry and nTPM abundance for five of six signature genes (HMOX1, ATF4, NFE2L2, AMFR, IGFBP6); PER1 lacked kidney IHC evidence.

*Provided as separate file: Supplementary_Fig_S10_HPA_IHC_panel.png*

**Supplementary Figure S11. CHARLS replication-cohort flow diagram. Of 17,708 wave-1 respondents, 2,318 had diabetes and 1,620 had complete AL biomarkers; 321 deaths were ascertained through 2023, and 920 participants had repeat creatinine in 2015 for the longitudinal kidney endpoints.**
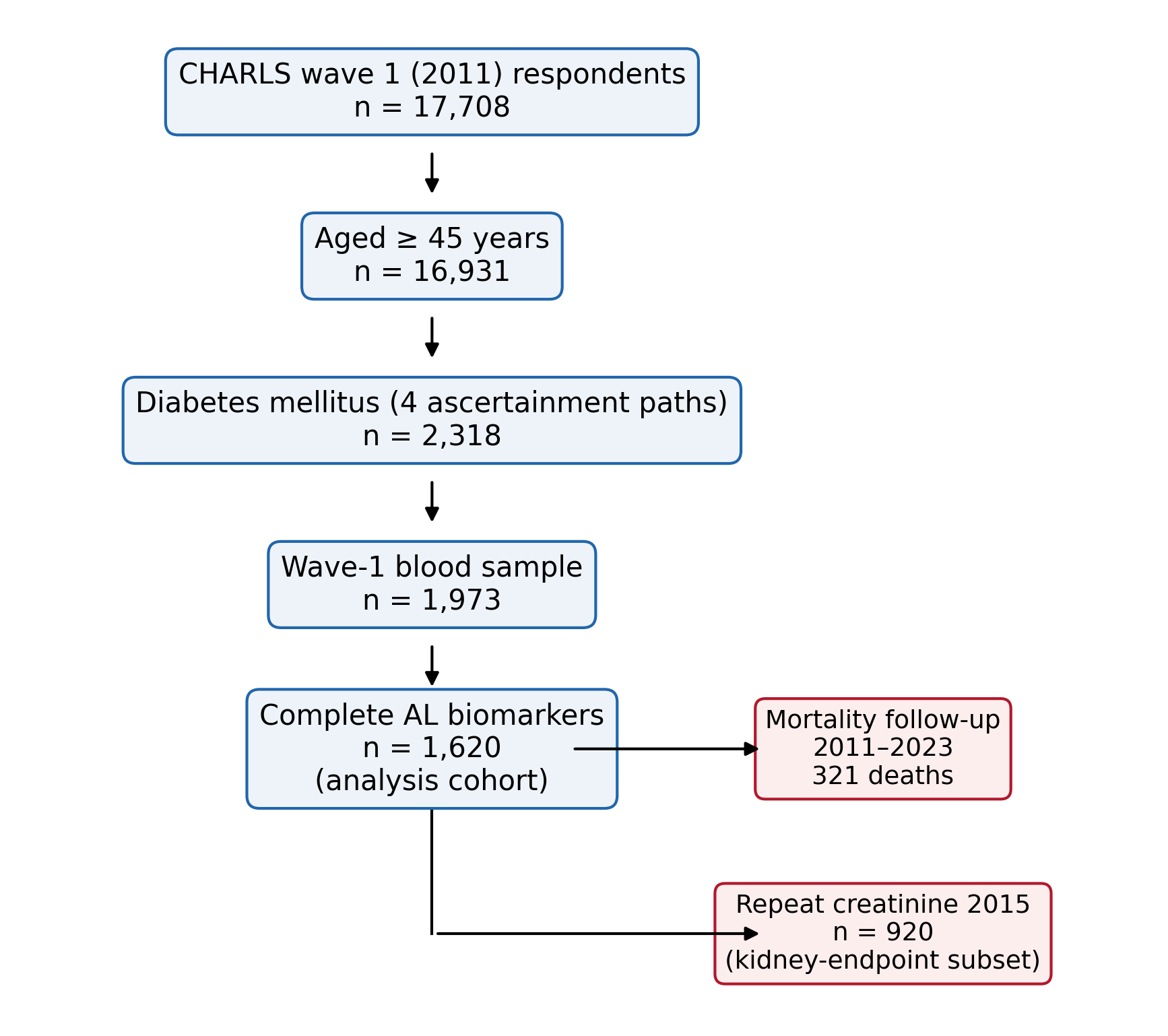

**Supplementary Figure S12. Clinical utility of the AL score for 10-year mortality prediction in NHANES (relocated from the main text). (A) Survey-weighted Cox nomogram (age, sex, AL, eGFR, log(UACR + 1)) for 5- and 10-year mortality. (B) Decile-level calibration of 10-year predictions against weighted observed event rates. (C) Decision-curve analysis: the full model (M3 + AL, weighted C-index 0.815 vs 0.808 without AL) provided the highest or near-highest net benefit across most of the 0.5–30% threshold range, converging with the AL-free model at higher thresholds.**
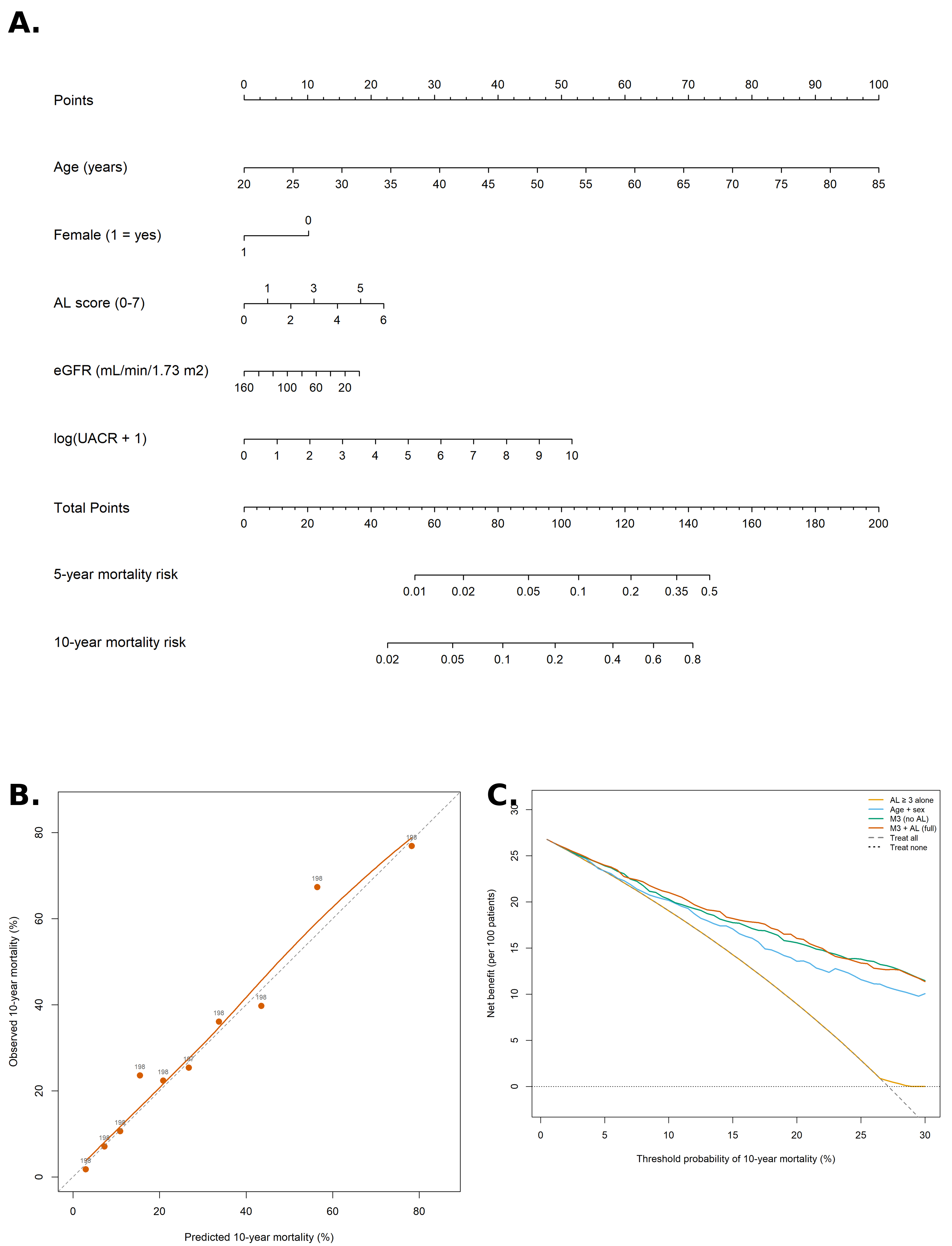

**Supplementary Figure S13. Dose–response between the continuous allostatic-load score (0–7) and the predicted probability of 4-year eGFR decline ≥ 30% in CHARLS (restricted cubic spline, weighted logistic Model 3; shaded band: 95% CI; grey bars: distribution of AL scores).**
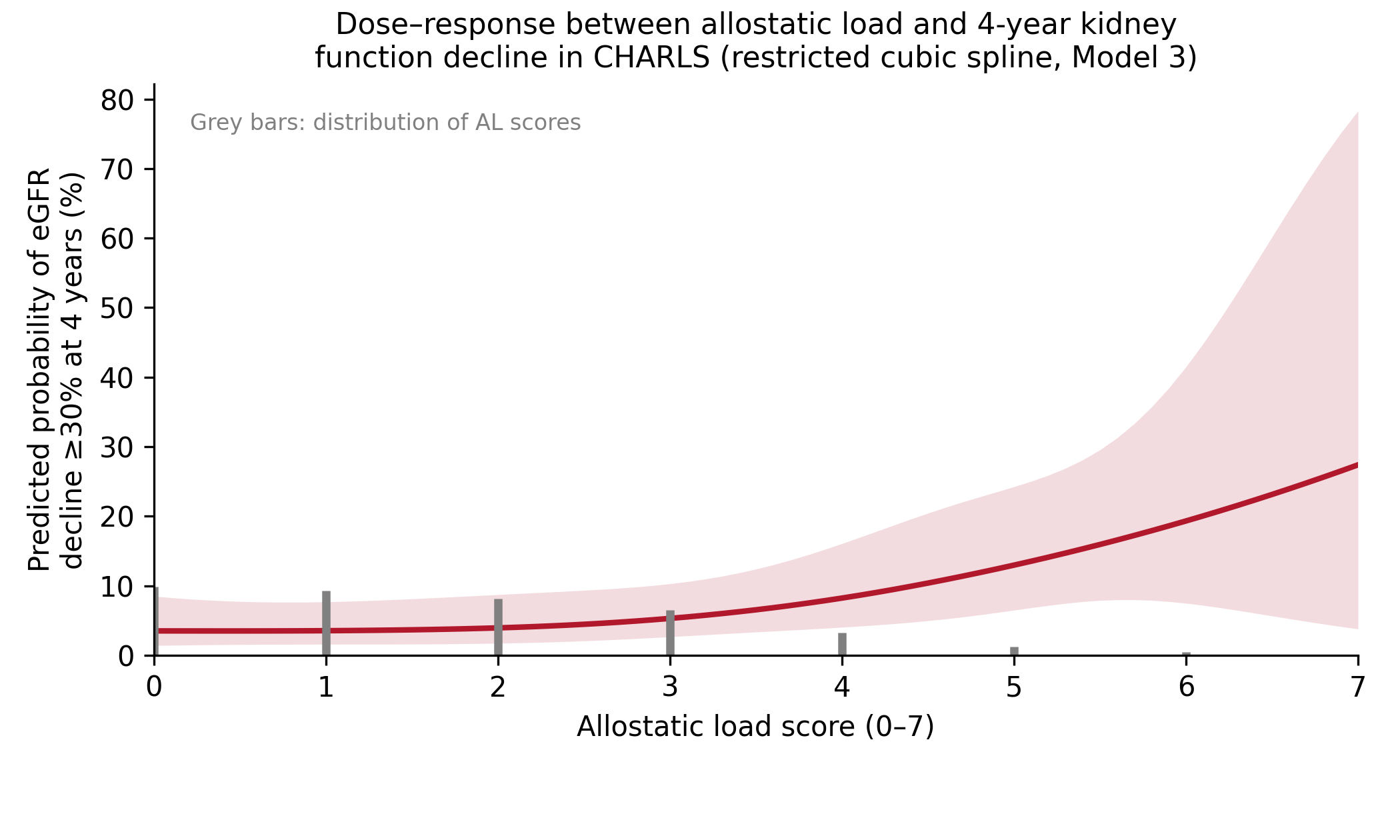
